# Somatic variants and possible second-hit mutations in aldosterone-producing adenomas

**DOI:** 10.64898/2026.11.29.26369217

**Authors:** Frederike Butz, Martina T. Mogl, Catarina Alisa Kunze, Nicole Hellmig, Gabriel Stölting, David Horst, Ute I. Scholl, Bernt Popp

## Abstract

**Background:** Aldosterone-producing adenomas (APAs) are the most common cause of unilateral primary aldosteronism and usually carry a somatic variant in one of a few ion-channel and transporter genes. Whether this variant suffices for both aldosterone excess and adenoma growth, or whether a second hit is needed, is unresolved.

**Methods:** In this retrospective single-center cohort, we studied 75 patients who underwent adrenalectomy for unilateral primary aldosteronism. Adenomas were screened by Sanger sequencing for the two *KCNJ5* hotspot variants. Adenomas without either variant underwent CYP11B2-guided tumor–normal exome sequencing, with the CYP11B2-positive and CYP11B2-negative regions of heterogeneous adenomas sequenced separately.

**Results:** A somatic variant in an established APA gene was found in 63 of 75 adenomas (84%): *KCNJ5* (42, 56%), *CACNA1D* (9, 12%), *ATP1A1* (5, 7%), *CTNNB1* (3, 4%), *ATP2B3* (2, 3%), *SLC30A1* (1, 1%), *MCOLN3* (1, 1%). The *KCNJ5* hotspot Sanger screen missed 5 of 40 *KCNJ5*-mutant adenomas (13%), all with variants outside the two codons read in the screen. In heterogeneous adenomas, the driver was confined to the CYP11B2-positive region. Outside the established genes, 107 somatic variants were verified against the matched normal, in 32 tumors of 31 patients. *SORBS2* was the only gene mutated in two patients (0.6 such genes expected by chance), and 6 genes overlapped with those mutated in published APAs (3.6 expected).

**Conclusions:** A *KCNJ5* hotspot Sanger screen misses a relevant share of *KCNJ5*-mutant adenomas; CYP11B2-guided next-generation sequencing should be the standard for genotyping APAs. In adenomas without a *KCNJ5* hotspot variant, a single somatic driver appears sufficient in most; *SORBS2*, mutated in two of them, remains a candidate somatic second hit.

## Introduction

Primary aldosteronism (PA) is the most common cause of secondary hypertension^1,2^ and leads to stroke, coronary artery disease, atrial fibrillation, heart failure and chronic kidney disease more often than primary hypertension does^3,4^. In unilateral PA, the most common cause is an aldosterone-producing adenoma (APA)^5,6^.

Studies guided by CYP11B2 immunohistochemistry have found somatic variants in established driver genes in 88–94% of APAs, mostly in ion channels and transporters^7–9^, including *KCNJ5*^10^, *CACNA1D*^11,12^, *ATP1A1*^12,13^, *ATP2B3*^13^, *CACNA1H*^14^, *CTNNB1*^15–17^, *CADM1*^18^, *CLCN2*^19,20^, *SLC30A1*^21^ and *MCOLN3*^22^, and *GNAQ*/*GNA11* with *CTNNB1*^23^. Large series have often been genotyped by Sanger sequencing of hotspot codons in tumor DNA taken without CYP11B2 guidance^24^. Such a screen misses variants outside the codons that are read, and Sanger sequencing reliably detects a variant only above an allele fraction of about 15–20%^25^.

Driver variants in the established genes are also common in aldosterone-producing micronodules, smaller lesions not apparent on hematoxylin and eosin staining that occur in the adrenal glands of healthy individuals and of patients with PA^26,27^. Whether a single driver causes both autonomous aldosterone secretion and the cell proliferation that presumably contributes to adenoma formation is debated. The one-hit model proposes that a single driver promotes both, so that an aldosterone-producing micronodule can proliferate into a nodule and an APA^26,28,29^. The two-hit model proposes that the driver alone does not lead to an adenoma, which requires a separate event that drives cell proliferation^23,29–31^. Resolving the question is complicated by heterogeneity. Adrenals with an APA, and also healthy adrenals, often contain CYP11B2-positive micronodules or nodules that can carry drivers other than those of the main adenoma^8,32^. APAs, especially *KCNJ5*-mutant ones, can also show heterogeneous CYP11B2 expression^8,33^. Cases with germline mosaicism for *KCNJ5* mutations show adrenocortical hyperplasia only in the regions carrying the mutation^34,35^. This suggests that *KCNJ5* variants suffice for aldosterone excess and proliferation; whether this holds for drivers in other genes remains to be determined.

The primary aim of this study was to identify the somatic driver variants of APAs in a retrospective PA cohort and to determine which drivers a *KCNJ5* hotspot Sanger screen missed. The secondary aim was to identify candidate second-hit variants that might cooperate with an established driver.

## Methods

### Data Availability

The analysis used the version-pinned public Snakemake workflows^36^ sm-alignment v0.7.0, sm-calling v1.5.2, sm-vcf-annotation v1.5.1, VariantCentrifuge v0.23.3, sm-cnv-calling v0.1.4 and plasmicheck v0.43.0 (Table S1). The sequencing data are human genomic data and are not deposited. Please see the Major Resources Table in the Supplemental Materials.

### Patients and Samples

We retrospectively included patients who underwent adrenalectomy for unilateral PA at the Department of Surgery, Campus Charité Mitte and Campus Virchow-Klinikum, Charité – Universitätsmedizin Berlin between January 2009 and July 2022. PA was diagnosed according to the Endocrine Society clinical practice guideline in force at the time of diagnosis (2008 or 2016), implemented in local standards^5,6^: screening by the aldosterone-to-renin ratio (cut-off 20 ng/l per ng/l), confirmation by an oral sodium loading or saline infusion test and lateralization by both adrenal venous sampling (AVS) and computed tomography (CT); when AVS was repeatedly unsuccessful, the indication for surgery was decided in a multidisciplinary case conference. Clinical data were taken from the medical records (Supplemental Methods). Patients were excluded if histological re-evaluation did not confirm an APA or if their exome data failed quality control (Figure 1A). The study was approved by the ethics committee of Charité – Universitätsmedizin Berlin (EA1/097/21); informed consent was not required for the retrospective analysis of archived material.

**Figure 1:**
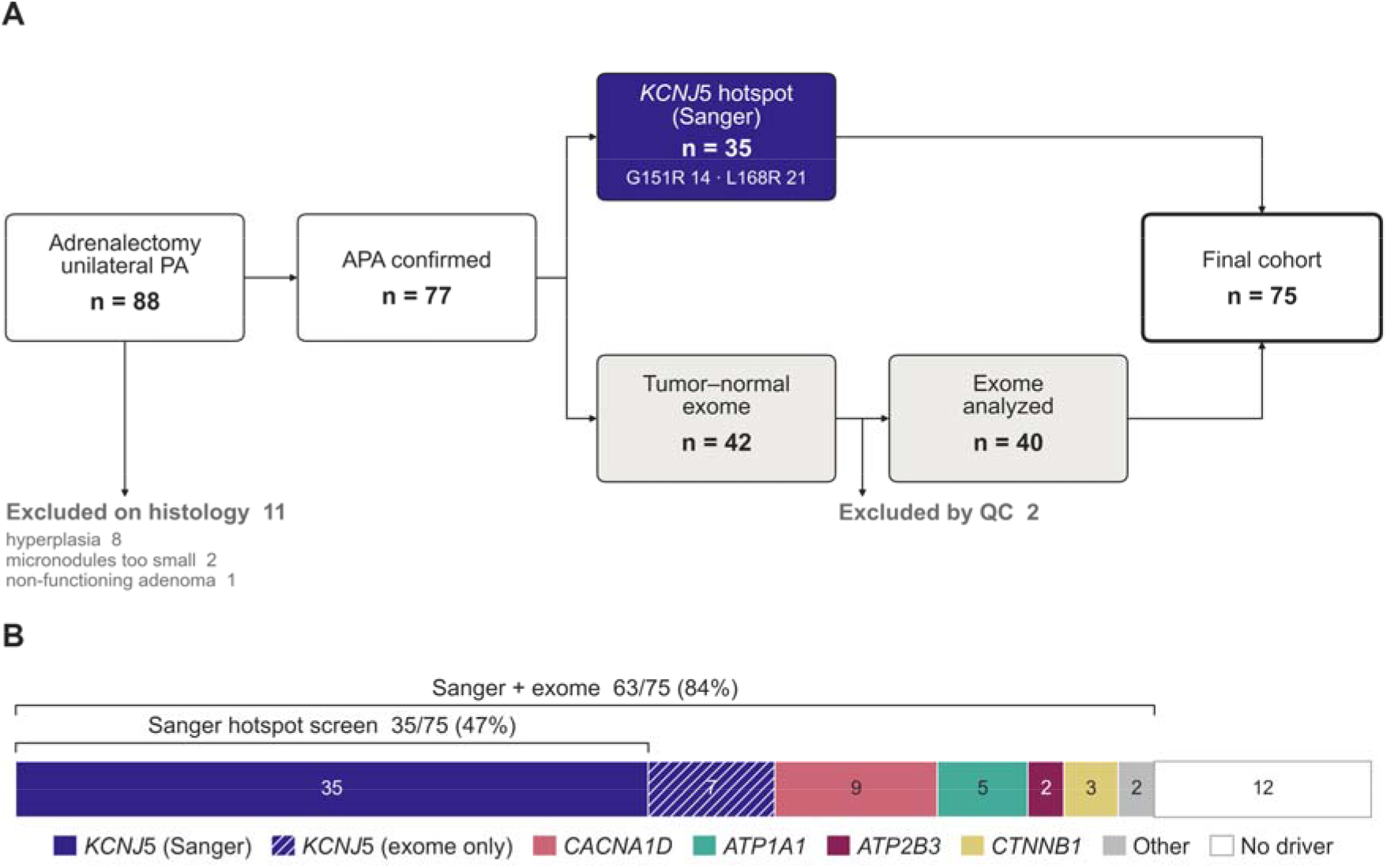
Patient flow and diagnostic yield. **A**, Patient flow; reasons for exclusion per library in Supplemental Data 1. **B**, Final cohort by driver gene and detecting method; brackets, adenomas with a driver found by the Sanger screen alone and by both methods.

### Histology and DNA Isolation

Formalin-fixed, paraffin-embedded (FFPE) adrenal sections were re-evaluated after hematoxylin and eosin staining and CYP11B2 immunohistochemistry and classified according to the HISTALDO consensus^37^ by a pathologist (C.A.K.). CYP11B2-positive tumor areas guided macrodissection, and normal adrenal tissue from the same sections served as the matched normal sample. In adenomas with heterogeneous CYP11B2 staining, the CYP11B2-positive and CYP11B2-negative regions were dissected and sequenced separately (Supplemental Methods).

### *KCNJ5* Screening and Exome Sequencing

Adenomas were screened by Sanger sequencing for the recurrent *KCNJ5* variants c.451G>A or c.451G>C p.(Gly151Arg) and c.503T>G p.(Leu168Arg) (primers in Table S2). Tumor and matched normal DNA of adenomas with neither variant underwent whole-exome sequencing at the BIH/MDC Genomics Technology Platform (SureSelect XT HS2 DNA Reagent Kit (Agilent, G9984A) with molecular barcodes, SureSelect XT HS Human All Exon V8 (Agilent) capture, NovaSeq X Plus (Illumina), paired-end reads of 101 bp).

### Sequence Analysis

Reads were aligned to GRCh38 with BWA-MEM^38^, and somatic variants were called with GATK Mutect2^39,40^ against the matched normal, with a model for FFPE artifacts and a panel of normals (Supplemental Methods). The curated APA hotspots were also genotyped directly from the reads; the read depth at each hotspot gives the lowest allele fraction at which a variant could have been detected in each library. In the 13 established APA genes (*KCNJ5*, *CACNA1D*, *ATP1A1*, *ATP2B3*, *CLCN2*, *CACNA1H*, *SLC30A1*, *CTNNB1*, *GNAQ*, *GNA11*, *CADM1*, *GNAS*, *MCOLN3*), somatic variants with a high or moderate predicted impact were retained after filters for read support, allele fraction and population frequency (Table S3). Copy number was analyzed with CNVkit^41^. Variants are described according to HGVS^42^ on MANE transcripts^43^ (*ATP1A1* NM_000701.8; *ATP2B3* NM_001001344.3; *CACNA1D* NM_000720.4, NM_001128840.3; *CTNNB1* NM_001904.4; *KCNJ5* NM_000890.5; *MCOLN3* NM_018298.11; *SLC30A1* NM_021194.3), with the numbering of the earlier literature beside them where it differs.

### Quality Control of Sample Identity and Purity

Each of the 97 sequenced libraries was checked genetically for identity against the whole cohort (Somalier^44^), sex, contamination, tumor DNA in the normal sample and exogenous DNA (Supplemental Methods; Figure S1). Libraries were assigned, used or excluded according to these checks, and tumors without a usable normal were analyzed in tumor-only mode (Figure S2). Supplemental Data 1 gives the outcome for every library.

### Candidate Second Hits

Somatic variants outside the established APA genes were evaluated as candidate second hits. Fixed filters reduced the 55,765 candidate calls to 2,242 for review. Each call was inspected in the aligned reads and re-counted in every library of the cohort and in the normal sample of the same patient (Supplemental Methods). Calls absent from that normal, or present there only at the level expected from tumor cells in the normal tissue, were counted as verified somatic; calls in tumors without a usable normal were counted as unverified. Recurrence was tested within our cohort and against published exome and targeted sequencing studies of APAs and aldosterone-producing nodules^11–13,18,20–22,45,46^ (Table S4), with a null model based on coding length and, as a sensitivity analysis, on dNdScv neutral mutation rates^47^.

### Statistical Analysis

Continuous variables are reported as mean ± standard deviation or median and interquartile range, and categorical variables as counts and percentages of the patients with available data (Table 1). In a comparison specified before the analysis, *KCNJ5*-mutant adenomas were compared with all other adenomas by Fisher’s exact or Mann–Whitney U test. Effect sizes are given with 95% CIs, and p values are unadjusted and descriptive (Supplemental Methods).

**Table 1:** Clinical characteristics of the patients by *KCNJ5* status. *KCNJ5*, *KCNJ5*-mutant by Sanger screen or exome; other, all other adenomas, including those without a driver. p, unadjusted (Methods; Table S5). DDD, defined daily doses.

| Characteristic | All (n = 75) | *KCNJ5* (n = 42) | Other (n = 33) | p |
|---|---|---|---|---|
| Female sex, n/N (%) | 36/75 (48) | 29/42 (69) | 7/33 (21) | <0.001 |
| Age at adrenalectomy, years, median (IQR); n | 50 (42–58); 75 | 44 (38–54); 42 | 56 (50–61); 33 | <0.001 |
| Tumor diameter (pathology), mm, median (IQR); n | 15 (12–20); 74 | 16 (14–20); 42 | 12 (10–18); 32 | 0.0023 |
| Serum potassium, mmol/l, median (IQR); n | 2.9 (2.5–3.3); 74 | 2.8 (2.5–3.3); 42 | 2.9 (2.6–3.3); 32 | 0.34 |
| Antihypertensive drugs, n, median (IQR); n | 2 (2–3); 74 | 2 (1–3); 41 | 3 (2–3); 33 | 0.13 |
| Antihypertensive DDD, median (IQR); n | 3.8 (2.0–5.6); 72 | 3.0 (2.0–4.5); 41 | 4.7 (3.0–6.2); 31 | 0.016 |
| Plasma aldosterone, ng/l, median (IQR); n | 331 (183–474); 67 | 311 (160–462); 38 | 356 (211–509); 29 | 0.55 |
| Aldosterone-to-renin ratio, median (IQR); n | 161 (80–275); 69 | 166 (89–241); 40 | 158 (46–285); 29 | 0.56 |
| Systolic blood pressure, mmHg, mean ± SD; n | 179 ± 25; 62 |  |  |  |
| Diastolic blood pressure, mmHg, mean ± SD; n | 106 ± 15; 62 |  |  |  |
| Direct renin concentration, ng/l, median (IQR); n | 2.4 (1.4–3.0); 67 |  |  |  |
| Left-sided, n/N (%) | 40/74 (54) |  |  |  |

## Results

### Patients

Of 88 patients who underwent adrenalectomy, 11 were excluded on histological re-evaluation and 2 by sequencing quality control, leaving 75 patients (Figure 1A). Their median age at adrenalectomy was 50 years (interquartile range 42–58), 36 (48%) were female, and the median tumor diameter was 15 mm (Table 1).

### *KCNJ5* Hotspot Screening

Of the 76 adenomas screened by Sanger sequencing, 35 carried a *KCNJ5* hotspot variant: c.451G>A or c.451G>C p.(Gly151Arg) in 14 and c.503T>G p.(Leu168Arg) in 21 (Figure 1A).

### Driver Variants in the Exomes

Exome sequencing of the remaining 40 adenomas identified a somatic variant in an established APA gene in 28 (70%; Figure 2, Table 2): *CACNA1D* in 9, *KCNJ5* in 7, *ATP1A1* in 5, *CTNNB1* in 3, *ATP2B3* in 2, *SLC30A1* in 1 and *MCOLN3* in 1. No adenoma carried driver variants in two genes. Of these drivers, 23 had already been reported in APAs (confirmed). The other 5 lay at a residue or in a region with reported drivers (probable; Supplemental Methods). To our knowledge, 4 driver variants had not been reported before: *ATP2B3* c.1274_1286delinsC p.(Leu425_Val429delinsPro); *CACNA1D* c.815T>C p.(Leu272Pro); *CACNA1D* c.4387A>T p.(Ile1463Phe); *KCNJ5* c.487_488insGTTTCCGAGTCATCACAGAGAAGTGTCCAG p.(Gly153_Pro162dup) (Figure S3). Figure 3 shows the variants on the protein topology beside those of published APA exomes, and Figure S4 on the channel structures.

**Figure 2:**
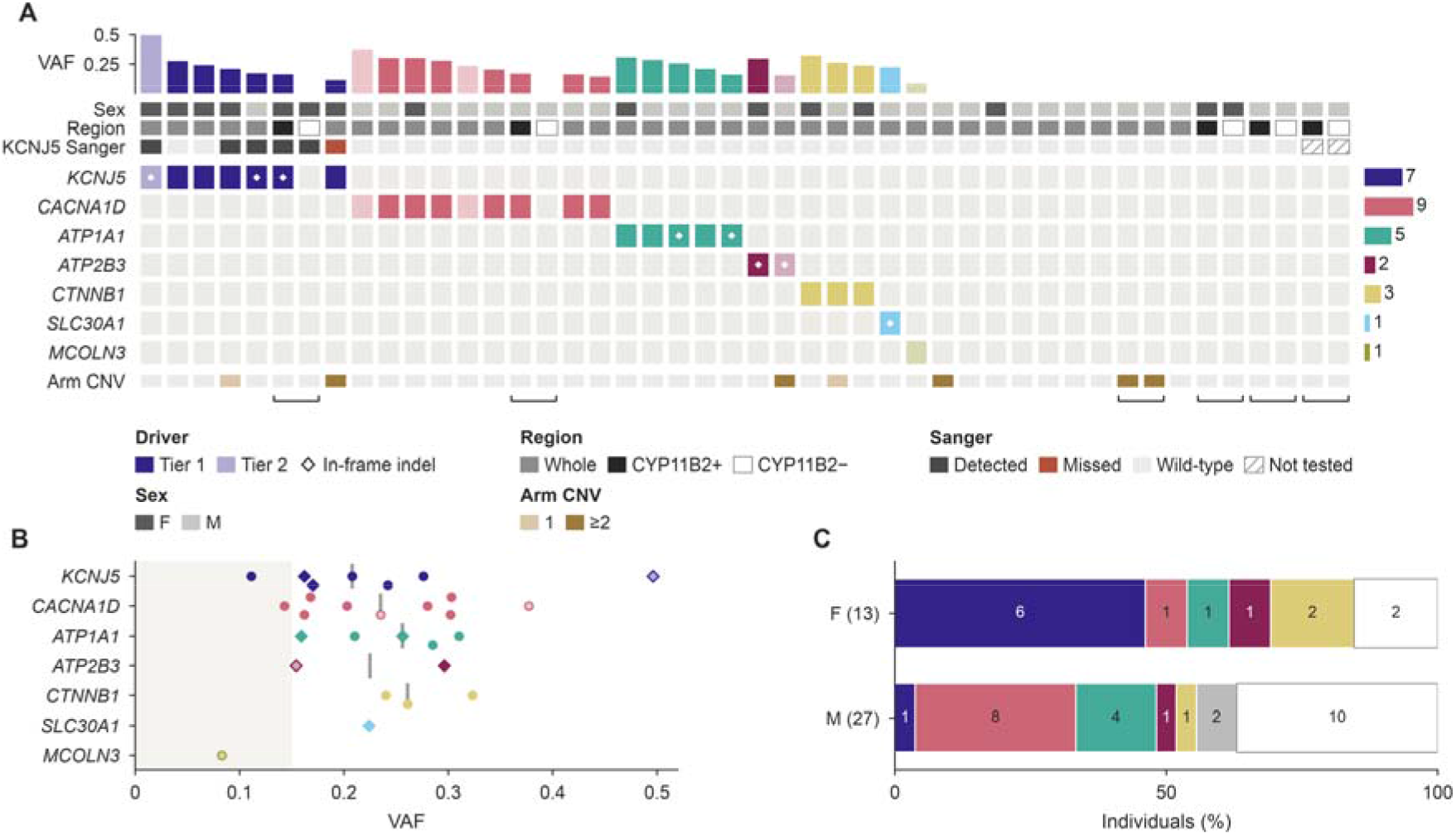
Somatic driver variants in the exome-sequenced adenomas. **A**, One column per tumor sample or region; regions of one adenoma are bracketed. Light color, probable driver; white diamond, in-frame indel; bars at right, patients per gene. **B**, Variant allele fraction (VAF) per gene; grey bar, median; shaded, below the sensitivity of Sanger sequencing^25^. *ATP2B3* lies on chromosome X; in men, its VAF is up to twice that of a heterozygous autosomal variant. **C**, Driver gene by sex. Variants are listed in Table 2.

**Figure 3:**
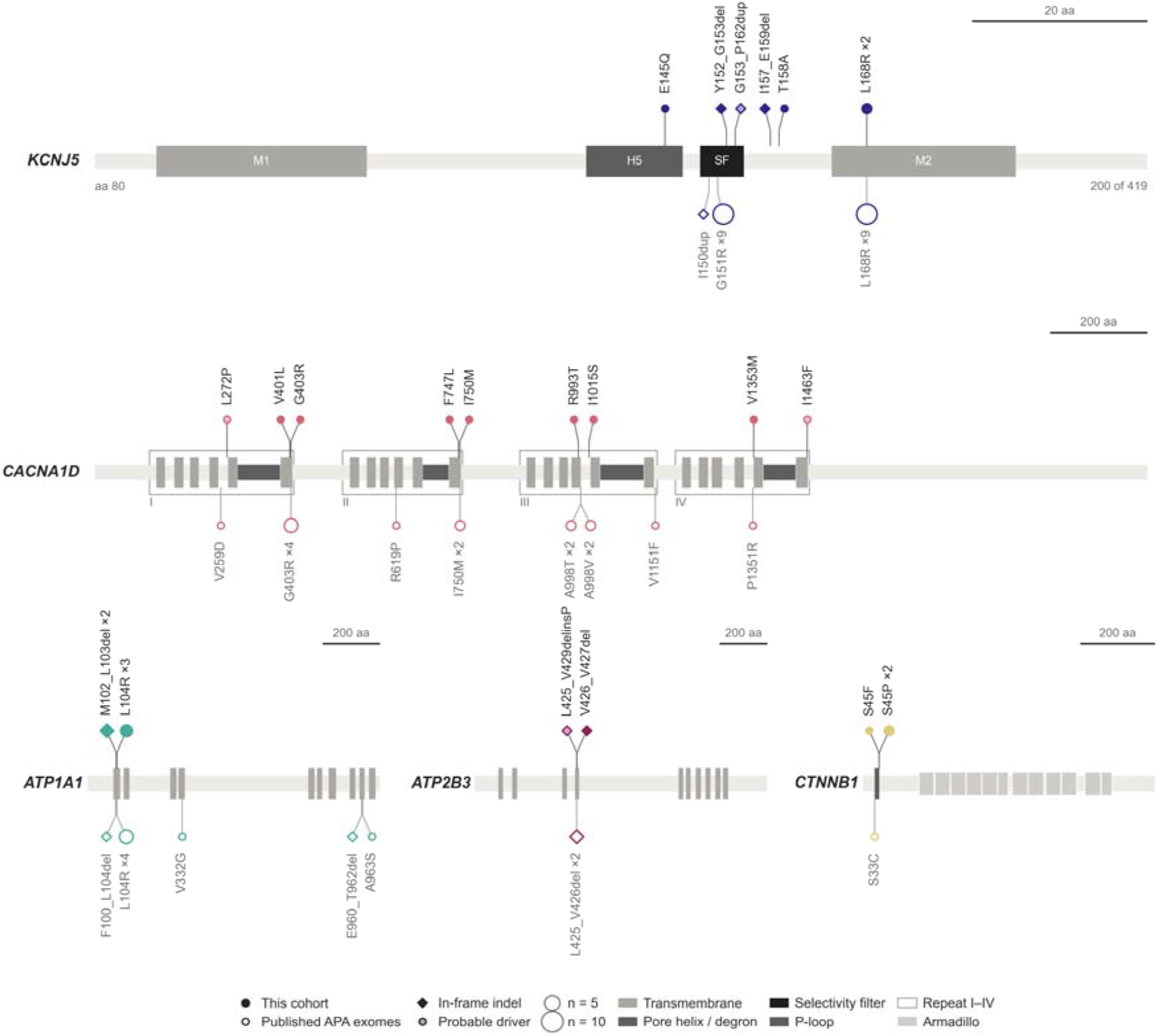
Driver variants on the protein topology, in this cohort (filled symbols, above) and in published APA exomes (open symbols, below). Protein features from UniProt: *KCNJ5*, transmembrane helices M1 and M2 with the pore helix (H5) and selectivity filter (SF), pore region only; *CACNA1D*, homologous repeats I–IV, each with six transmembrane segments (S1–S6) and the pore-lining P-loop between S5 and S6; ATPases, transmembrane helices. Symbol size is proportional to the number of tumors; one-letter labels, full nomenclature in Table 2.

**Table 2:** Somatic driver variants in the exome-sequenced adenomas. Transcripts as in the Methods; ^a^ transcript NM_000720.4; Literature numbering, the numbering of earlier APA reports, on NM_000720.4. VAF, variant allele fraction in the tumor; –, no driver variant detected. Mode: TN, tumor versus matched normal; TO, tumor only (Supplemental Data 1). Driver: C, confirmed (reported in APAs); P, probable (Supplemental Methods). Suffixes: T, tumor; TS, punch biopsy; F and NF, CYP11B2-positive and -negative region of a heterogeneous adenoma.

| Tumor | Gene | cDNA | Protein | Literature numbering | VAF (%) | Mode | Driver |
|---|---|---|---|---|---|---|---|
| APA1-T | *CACNA1D* | c.2978G>C | p.(Arg993Thr) | c.3038G>C p.(Arg1013Thr) | 30 | TN | C |
| APA10-T | *ATP2B3* | c.1274_1286delinsC | p.(Leu425_Val429delinsPro) |  | 15 | TN | P |
| APA12-T | *CACNA1D* | c.815T>C | p.(Leu272Pro) |  | 24 | TN | P |
| APA13-T | *KCNJ5* | c.472A>G | p.(Thr158Ala) |  | 21 | TN | C |
| APA15-T | *ATP1A1* | c.303_309delinsC | p.(Met102_Leu103del) |  | 16 | TN | C |
| APA17-T | *CACNA1D* | c.4387A>T | p.(Ile1463Phe) | c.4447A>T p.(Ile1483Phe) | 38 | TN | P |
| APA18-T | – |  |  |  |  | TN |  |
| APA19-T | – |  |  |  |  | TO |  |
| APA23-TS | *KCNJ5* | c.503T>G | p.(Leu168Arg) |  | 24 | TO | C |
| APA25-T | *CACNA1D* | c.3044T>G | p.(Ile1015Ser) | c.3104T>G p.(Ile1035Ser) | 16 | TO | C |
| APA29-T | *CTNNB1* | c.134C>T | p.(Ser45Phe) |  | 24 | TO | C |
| APA31-T | *ATP1A1* | c.304_309delATGTTA | p.(Met102_Leu103del) |  | 26 | TN | C |
| APA34-T | *ATP1A1* | c.311T>G | p.(Leu104Arg) |  | 28 | TN | C |
| APA36-T | – |  |  |  |  | TN |  |
| APA41-T | *CACNA1D* | c.1201G>C | p.(Val401Leu) |  | 14 | TN | C |
| APA43-T | – |  |  |  |  | TN |  |
| APA44-T | – |  |  |  |  | TN |  |
| APA47-T | *SLC30A1* | c.145_165delCTGGCGCTGGTGGTGGCGCTG | p.(Leu49_Leu55del) |  | 22 | TN | C |
| APA48-T | *KCNJ5* | c.433G>C | p.(Glu145Gln) |  | 11 | TO | C |
| APA49-T | – |  |  |  |  | TN |  |
| APA51-T | *CACNA1D* | c.4057G>A | p.(Val1353Met) | c.4117G>A p.(Val1373Met) | 20 | TO | C |
| APA52-T | – |  |  |  |  | TN |  |
| APA53-T | *ATP1A1* | c.311T>G | p.(Leu104Arg) |  | 21 | TN | C |
| APA55-T | *CTNNB1* | c.133T>C | p.(Ser45Pro) |  | 26 | TO | C |
| APA58-T | *KCNJ5* | c.503T>G | p.(Leu168Arg) |  | 28 | TN | C |
| APA59-T | *CACNA1D* | c.2250C>G | p.(Ile750Met) | c.2310C>G p.(Ile770Met) | 28 | TN | C |
| APA61-T | – |  |  |  |  | TN |  |
| APA61-TS | – |  |  |  |  | TN |  |
| APA72-T | *CACNA1D* | c.1207G>C<sup>a</sup> | p.(Gly403Arg) |  | 30 | TN | C |
| APA74-T | *ATP2B3* | c.1277_1282delTCGTGG | p.(Val426_Val427del) |  | 30 | TN | C |
| APA75-T | *KCNJ5* | c.487_488insGTTTCCGAGTCATCACAGAGAAGTGTCCAG | p.(Gly153_Pro162dup) |  | 50 | TN | P |
| APA78-T | – |  |  |  |  | TN |  |
| APA79-T | *MCOLN3* | c.1243T>A | p.(Phe415Ile) |  | 8 | TN | P |
| APA81-T | *ATP1A1* | c.311T>G | p.(Leu104Arg) |  | 31 | TO | C |
| APA86-T | *CTNNB1* | c.133T>C | p.(Ser45Pro) |  | 32 | TO | C |
| APA87-T | *KCNJ5* | c.453_458delGTATGG | p.(Tyr152_Gly153del) |  | 17 | TN | C |
| iAPA1-F | *CACNA1D* | c.2239T>C | p.(Phe747Leu) | c.2299T>C p.(Phe767Leu) | 17 | TN | C |
| iAPA1-NF | – |  |  |  |  | TN |  |
| iAPA2-F | – |  |  |  |  | TN |  |
| iAPA2-NF | – |  |  |  |  | TN |  |
| iAPA3-F | *KCNJ5* | c.470_478delTCACAGAGA | p.(Ile157_Glu159del) |  | 16 | TN | C |
| iAPA3-NF | – |  |  |  |  | TN |  |
| iAPA5-F | – |  |  |  |  | TN |  |
| iAPA5-NF | – |  |  |  |  | TN |  |
| iAPA6-F | – |  |  |  |  | TN |  |
| iAPA6-NF | – |  |  |  |  | TN |  |

Exome sequencing found a somatic *KCNJ5* variant in 7 adenomas without a hotspot variant in the Sanger screen (Figure 4A). Of these, 5 lay outside the two codons read in the screen, all in or next to the selectivity filter of the channel pore (Table 2). All lay within the amplicon; on re-reading the whole trace, 4 were visible, including the 3 in-frame indels (mixed signal from the indel onward); c.433G>C p.(Glu145Gln) in APA48 (11.1%) lay below Sanger sensitivity (Figure S5). The other 2 carried c.503T>G p.(Leu168Arg); for these, the Sanger screen and the exome had analyzed different DNA, so the results could not be compared (Supplemental Results). The hotspot screen thus missed 5 of 40 *KCNJ5*-mutant adenomas (13%).

**Figure 4:**
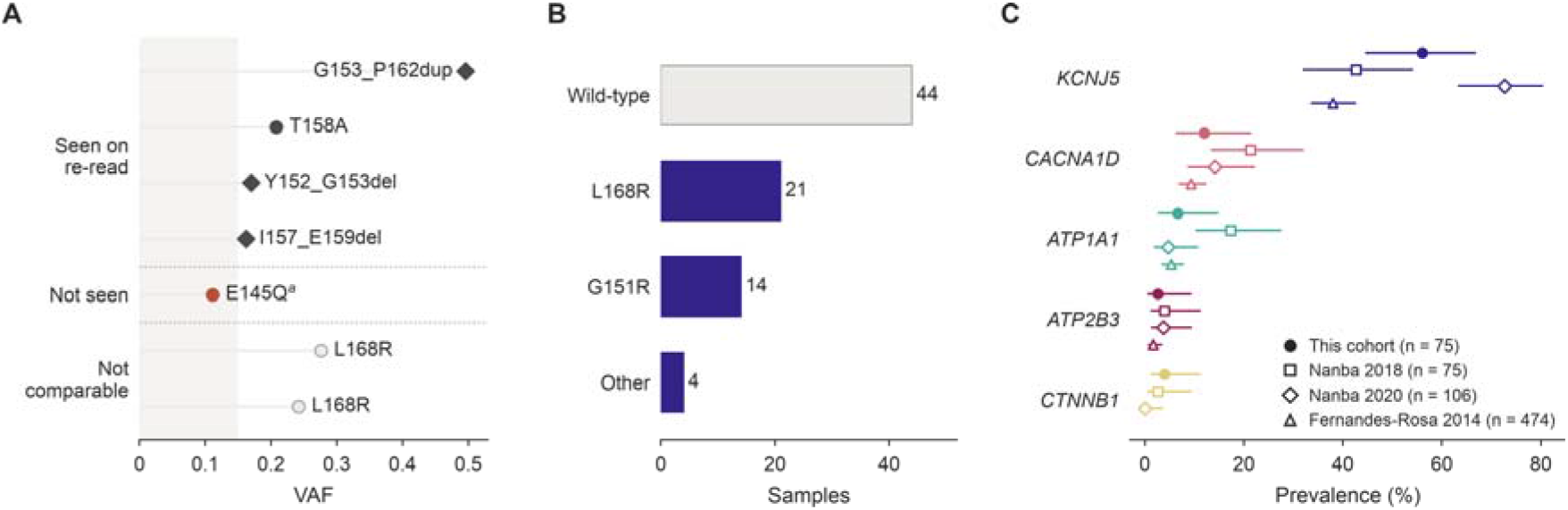
*KCNJ5* variants and the hotspot Sanger screen. **A**, *KCNJ5* variants found by exome sequencing, by VAF and by whether the Sanger trace showed them on re-reading; shaded, below Sanger sensitivity; ^a^ below Sanger sensitivity; not comparable, Sanger and exome done on different DNA (Supplemental Results; Figure S5). **B**, Sanger screen results. **C**, Driver prevalence in this cohort (filled symbols) and published cohorts (open symbols)^7,24,51^, with Wilson 95% CIs.

Combining both methods, a driver variant was identified in 63 of 75 adenomas (84%; Figure 1B), or in 58 (77%) counting only confirmed drivers. *KCNJ5* was the most frequently affected gene (42 adenomas, 56%), followed by *CACNA1D* (9, 12%); Figure 4C compares these frequencies with published cohorts. No driver was found in 12 exome-sequenced adenomas, and in 2 of them the *KCNJ5* hotspots could not be assessed (Supplemental Data 1). In these adenomas, the detection limit at the least covered hotspot was 5–20% allele fraction (median 12%), below the median driver allele fraction of 24%. No exome-sequenced tumor, including the 3 *CTNNB1*-mutant ones, had a call at the *GNAQ* or *GNA11* Gln209 or the *GNAS* Arg201 hotspots, all covered by at least 30 reads.

### *KCNJ5* Status and Clinical Phenotype

Patients with a *KCNJ5*-mutant adenoma were more often female than the other patients (69% vs 21%; difference 48 percentage points, 95% CI 25–64). They were also younger (Hodges–Lehmann difference -11 years, 95% CI -16 to -6; Table 1). When the patients were classified by the Sanger screen alone, the 7 *KCNJ5*-mutant adenomas found only by exome sequencing were counted as other. With this classification the female excess fell to 33 percentage points (95% CI 11–52), and the age difference to -9 years (Table S5).

### Adenomas With Heterogeneous CYP11B2 Staining

Of the 5 adenomas with heterogeneous CYP11B2 staining (Figure S6A), 2 carried a driver variant (iAPA1, iAPA3). In each, the variant was found only in the CYP11B2-positive region; the CYP11B2-negative region had no variant reads at the driver position (0 of 95 and 0 of 150; Figure S6B). No driver was found in either region of the other adenomas. Outside the drivers, 12 somatic calls were verified in the CYP11B2-positive and 1 in the CYP11B2-negative regions (*ALOX12*); none of the latter lay in an APA or cancer gene, and no verified call was shared between the regions (Supplemental Results).

### Copy-Number Alterations

Copy-number profiles of 46 exome analyses from 40 adenomas were largely flat (Figure S7). Arm-level events were found in 5 adenomas: APA10 (19p gain, 19q gain; *ATP2B3*); APA13 (12p loss; *KCNJ5*); APA48 (Xp loss, Xq loss; *KCNJ5*); APA55 (9q gain; *CTNNB1*); APA61 (11p loss, 22q loss; no driver) (Supplemental Methods and Results).

### Candidate Second Hits

Of the 2,242 reviewed calls, 107 were verified somatic, in 32 tumors of 31 patients. Another 8 calls in tumors without a usable normal remained unverified (Supplemental Data 2).

One gene, *SORBS2*, carried a verified somatic call in two patients: *SORBS2* c.3685-5T>G p.? in APA15 (11.5%); *SORBS2* c.446delG p.(Ser149fs) in APA17 (28.2%). Both are of loss-of-function type, a splice-region variant predicted to cause exon skipping and a frameshift, and both adenomas also carried an established driver (*ATP1A1* in APA15, *CACNA1D* in APA17). Under the null model, 0.6 genes with a verified call in two or more patients were expected by chance (observed 1, p = 0.45; Supplemental Methods).

Of the 106 genes with a verified call, 6 (*AP1B1*, *SSC5D*, *RIMS1*, *PRPF8*, *ASH1L*, *FSIP2*) were mutated in published APAs, each in a single published tumor, against 3.6 expected from gene length (p = 0.15). All are long genes, each longer than 86.1% of genes, and none was significant after correction for multiple testing (Figure S8). With 31 tumor–normal exomes, the power to detect a recurrent gene exceeded 80% only if it was mutated in at least 15% of adenomas (Supplemental Methods and Results).

Besides *SORBS2*, the most plausible single candidate was the *PIK3CA* variant, which is classified as likely pathogenic (ClinVar VCV000218236, one submitter, for megalencephaly-capillary malformation-polymicrogyria syndrome) and lies in the linker between the adaptor-binding domain (residues 16–105) and the Ras-binding domain (residues 187–289). In the 17 tumors with a purity estimate, 23 of 44 verified calls were subclonal relative to the driver (median cancer cell fraction 50%; Supplemental Data 2). This points to late or passenger events.

## Discussion

In this single-center cohort, a *KCNJ5* hotspot Sanger screen followed by CYP11B2-guided tumor–normal exome sequencing identified a somatic driver variant in 84% of APAs. This is close to the 88–94% of earlier CYP11B2-guided studies^7,8^ and well above the 54% of a large European series that sequenced hotspots without CYP11B2 guidance^24^. The *KCNJ5* share (56%) is higher than the 34–47% reported in European and North American cohorts^7,8,48,49^ and in a meta-analysis of Western studies^50^, but lower than the 73% in Japanese patients^51^.

Screening only the two recurrent *KCNJ5* codons underestimated the role of this gene: 5 of the 40 *KCNJ5*-mutant adenomas carried other variants, all near the selectivity filter of the channel pore, where the first gain-of-function variants were described^10,49^. Sequencing the whole *KCNJ5* coding region in CYP11B2-guided samples found a similar share of non-hotspot variants^7^. A hotspot screen therefore misclassifies a relevant fraction of *KCNJ5*-mutant tumors as *KCNJ5*-negative, and this distorts genotype–phenotype associations. The known female predominance and younger age of *KCNJ5*-mutant patients^50^ were more pronounced with the complete genotype than with the hotspot screen.

Sanger sequencing is also limited by its sensitivity^25^. APAs contain non-tumor adrenocortical, stromal and endothelial cells, and a heterozygous driver is present in at most half of the tumor DNA. In the exome-sequenced adenomas, the median driver allele fraction was 24% (range 8–50%), and 9 of 28 drivers were below 20% (Figure 2B). Small adenomas, heterogeneous adenomas with few CYP11B2-positive cells and archival FFPE tissue are therefore at risk of a false-negative Sanger result. In another cohort, CYP11B2-guided targeted sequencing found a driver, mostly in *CACNA1D*, in most adenomas that had been negative on Sanger sequencing of unguided tumor tissue^8^. Next-generation sequencing detects lower allele fractions and gives a detection limit for every sample, so that a negative result can be interpreted. CYP11B2-guided next-generation sequencing of a gene panel or the exome should therefore replace hotspot Sanger screening as the standard for genotyping APAs^7,8^.

*CACNA1D* was the most frequently mutated gene in the adenomas without a *KCNJ5* hotspot variant. Variants in this large channel cluster much less than those in *KCNJ5*^9^. The probable *CACNA1D* variants lie in gating regions that also carry published APA variants (Figure S4), which makes a functional effect plausible. The *MCOLN3* variant c.1243T>A p.(Phe415Ile) was reported from this cohort as one of the first somatic *MCOLN3* variants in APAs; two other *MCOLN3* variants increased aldosterone synthase expression and aldosterone production in adrenocortical cells^22^.

In the 2 heterogeneous adenomas with a driver, the variant was restricted to the CYP11B2-positive region. This agrees with earlier multi-region studies of APAs with heterogeneous CYP11B2 expression^14,52^. In contrast, another study found the same *KCNJ5* variant in CYP11B2-positive and CYP11B2-negative areas of two APAs^8^, although the areas were smaller and more interspersed. In our study, the CYP11B2-negative regions carried no candidate proliferation driver and shared no verified somatic variant with the CYP11B2-positive regions. Our data therefore cannot tell whether the two parts are independent clones, or whether the CYP11B2-negative part is a precursor from which the aldosterone-producing clone arose by acquiring the driver or a second hit. Variants below the detection limit of the exome cannot be excluded.

No driver variant was found in 12 adenomas (16% of the cohort). The variable fraction of adenoma cells in macrodissected FFPE tissue limits the detection of heterozygous variants. In line with prior work^10^, we found no major somatic copy-number alterations: only 1 of the 12 adenomas without a driver had an arm-level event, arguing against large copy-number alterations as drivers of these adenomas. A driver beyond the reach of the exome, such as a structural or non-coding variant, cannot be excluded.

No somatic second-hit gene recurred beyond chance, and somatic variants did not accumulate in the Wnt signaling pathway (Supplemental Results). Together with the few coding somatic variants per adenoma, this is consistent with a single driver in an established gene sufficing in most APAs, although other genetic or non-genetic contributions cannot be excluded. *SORBS2*, the only gene mutated in two patients, did not exceed chance (0.6 such genes expected), but it is the best candidate for further study: The two variants are distinct, absent from gnomAD, and the gene is well expressed in the adrenal gland^53^. It encodes a cytoskeletal adaptor that regulates the expression and function of BK potassium channels in vascular smooth muscle cells^54^; whether it shapes the membrane potential or calcium signaling of zona glomerulosa cells is unknown. In several cancers, *SORBS2* acts as a tumor suppressor that limits cell proliferation, tumor growth or metastasis^55–58^, which fits the loss-of-function type of both variants; neither its expression nor a role in cell proliferation has been reported in APAs.

The power of our second-hit analysis is limited, however. FFPE DNA and the low mutational burden of APAs leave few variants per tumor, and subclonal second hits below the detection limit of the exome would be missed. Several published studies list only part of their somatic variants, which limits the comparison with the literature. Tumor-only designs cannot separate somatic from germline or blood-derived variants: In APA44, *DNMT3A* c.1567G>T p.(Glu523*) would have appeared in a tumor-only analysis as a candidate driver of an adenoma without an established driver, but it was present at the same allele fraction in the matched normal (Supplemental Results).

This study is retrospective, comes from a single center, included only patients selected for surgery and used archival FFPE tissue. The probable drivers have not been tested functionally. Candidate second hits could only be assessed in the exome-sequenced adenomas, not in those with a *KCNJ5* hotspot variant found by Sanger sequencing, so our second-hit findings predominantly apply to adenomas without a *KCNJ5* hotspot variant. However, exome sequencing of *KCNJ5*-mutant APAs in a prior study similarly did not identify additional somatic events that would explain proliferation^45^.

### Perspectives

In this cohort, the *KCNJ5* hotspot Sanger screen missed 13% of *KCNJ5*-mutant adenomas because their variants lay outside the two codons that were read. Reading the whole amplicon would recover most of them, but low allele fractions in tissue DNA still limit the sensitivity of Sanger sequencing. Studies of genotype–phenotype relationships in PA therefore need CYP11B2-guided next-generation sequencing with a stated detection limit for each sample. Larger tumor–normal studies that include *KCNJ5*-mutant adenomas should test *SORBS2* and pathway-level hypotheses and settle whether a second event contributes to adenoma growth.

## Supporting information

Major Resources Table

## Declaration of Generative AI and AI-Assisted Technologies in the Manuscript Preparation Process

During the preparation of this work the authors used Anthropic Claude (Claude 3.5 to Claude Opus 5.5) to support software development, data analysis scripting, figure generation, language refinement and consistency of formatting. After using these tools, the authors reviewed and edited the content as needed and take full responsibility for the content of the publication.

## Novelty and Relevance

### What Is New?

- A *KCNJ5* hotspot Sanger screen missed 13% of *KCNJ5*-mutant adenomas, all with variants outside the two codons read, which exome sequencing detected.
- In adenomas without a *KCNJ5* hotspot variant, no somatic second-hit gene recurred beyond chance beside the established drivers; *SORBS2*, mutated in two of them, remains a candidate.

### What Is Relevant?

- Aldosterone-producing adenomas cause surgically curable hypertension, and their somatic driver links genotype to phenotype.

### Clinical/Pathophysiological Implications?

- CYP11B2-guided next-generation sequencing, not hotspot Sanger screening, should be used to genotype aldosterone-producing adenomas.
- Second-hit studies of aldosterone-producing adenomas need matched normal tissue, because tumor-only calls include germline and blood-derived variants.

## References

1. Monticone, S. et al. Prevalence and Clinical Manifestations of Primary Aldosteronism Encountered in Primary Care Practice. Journal of the American College of Cardiology 69, 1811–1820 (2017).

2. Brown, J. et al. The Unrecognized Prevalence of Primary Aldosteronism: A Cross-sectional Study. Annals of Internal Medicine 173, 10–20 (2020).

3. Monticone, S. et al. Cardiovascular events and target organ damage in primary aldosteronism compared with essential hypertension: A systematic review and meta-analysis. The Lancet Diabetes & Endocrinology 6, 41–50 (2018).

4. Hundemer, G., Curhan, G., Yozamp, N., Wang, M. & Vaidya, A. Renal Outcomes in Medically and Surgically Treated Primary Aldosteronism. Hypertension 72, 658–666 (2018).

5. Funder, J. W. et al. The Management of Primary Aldosteronism: Case Detection, Diagnosis, and Treatment: An Endocrine Society Clinical Practice Guideline. The Journal of Clinical Endocrinology & Metabolism 101, 1889–1916 (2016).

6. Adler, G. et al. Primary Aldosteronism: An Endocrine Society Clinical Practice Guideline. The Journal of Clinical Endocrinology and Metabolism 110, 2453–2495 (2025).

7. Nanba, K. et al. Targeted Molecular Characterization of Aldosterone-Producing Adenomas in White Americans. The Journal of Clinical Endocrinology and Metabolism 103, 3869–3876 (2018).

8. De Sousa, K. et al. Genetic, Cellular, and Molecular Heterogeneity in Adrenals With Aldosterone-Producing Adenoma. Hypertension 75, 1034–1044 (2020).

9. Scholl, U. I. Genetics of Primary Aldosteronism. Hypertension 79, 887–897 (2022).

10. Choi, M. et al. K^+^ Channel Mutations in Adrenal Aldosterone-Producing Adenomas and Hereditary Hypertension. Science 331, 768–772 (2011).

11. Scholl, U. I. et al. Somatic and germline CACNA1D calcium channel mutations in aldosterone-producing adenomas and primary aldosteronism. Nature Genetics 45, 1050–1054 (2013).

12. Azizan, E. A. B. et al. Somatic mutations in ATP1A1 and CACNA1D underlie a common subtype of adrenal hypertension. Nature Genetics 45, 1055–1060 (2013).

13. Beuschlein, F. et al. Somatic mutations in ATP1A1 and ATP2B3 lead to aldosterone-producing adenomas and secondary hypertension. Nature Genetics 45, 440–444 (2013).

14. Nanba, K. et al. Somatic CACNA1H Mutation As a Cause of Aldosterone-Producing Adenoma. Hypertension 75, 645–649 (2020).

15. Tadjine, M., Lampron, A., Ouadi, L. & Bourdeau, I. Frequent mutations of β-catenin gene in sporadic secreting adrenocortical adenomas. Clinical Endocrinology 68, 264–270 (2008).

16. Teo, A. et al. Pregnancy, Primary Aldosteronism, and Adrenal CTNNB1 Mutations. The New England Journal of Medicine 373, 1429–36 (2015).

17. Åkerström, T. et al. Activating mutations in CTNNB1 in aldosterone producing adenomas. Scientific Reports 6, 19546 (2016).

18. Wu, X. et al. Somatic mutations of CADM1 in aldosterone-producing adenomas and gap junction-dependent regulation of aldosterone production. Nature Genetics 55, 1009–1021 (2023).

19. Dutta, R. K. et al. A somatic mutation in CLCN2 identified in a sporadic aldosterone-producing adenoma. European Journal of Endocrinology 181, K37–K41 (2019).

20. Rege, J. et al. Identification of Somatic Mutations in CLCN2 in Aldosterone-Producing Adenomas. Journal of the Endocrine Society 4, bvaa123 (2020).

21. Rege, J. et al. Somatic SLC30A1 mutations altering zinc transporter ZnT1 cause aldosterone-producing adenomas and primary aldosteronism. Nature Genetics 55, 1623–1631 (2023).

22. Rooyen, D. van et al. Somatic Mutations in *MCOLN3* Are Associated With Aldosterone-Producing Adenomas. Hypertension 82, 1778–1788 (2025).

23. Zhou, J. et al. Somatic mutations of GNA11 and GNAQ in CTNNB1-mutant aldosterone-producing adenomas presenting in puberty, pregnancy or menopause. Nature Genetics 53, 1360–1372 (2021).

24. Fernandes-Rosa, F. L. et al. Genetic Spectrum and Clinical Correlates of Somatic Mutations in Aldosterone-Producing Adenoma. Hypertension 64, 354–361 (2014).

25. Tsiatis, A. C. et al. Comparison of Sanger Sequencing, Pyrosequencing, and Melting Curve Analysis for the Detection of KRAS Mutations. The Journal of Molecular Diagnostics 12, 425–432 (2010).

26. Nishimoto, K. et al. Aldosterone-stimulating somatic gene mutations are common in normal adrenal glands. Proceedings of the National Academy of Sciences of the United States of America 112, E4591–9 (2015).

27. Omata, K. et al. Cellular and Genetic Causes of Idiopathic Hyperaldosteronism. Hypertension 72, 874–880 (2018).

28. Omata, K. et al. Aldosterone-Producing Cell Clusters Frequently Harbor Somatic Mutations and Accumulate With Age in Normal Adrenals. Journal of the Endocrine Society 1, 787–799 (2017).

29. Sun, Z. et al. Integrated Transcriptomics Reveals Evolutionary Trajectories and Cell Density-Dependent Mechanisms in Aldosterone-Producing Adenomas. Advanced Science 13, e05410 (2026).

30. Nanba, K. et al. Double somatic mutations in CTNNB1 and GNA11 in an aldosterone-producing adenoma. Frontiers in Endocrinology 15, 1286297 (2024).

31. Gao, Y. et al. Two-hit model for the development of aldosterone-producing adenoma: Supporting from two new cases. Journal of Hypertension 43, 544–548 (2025).

32. Fernandes-Rosa, F. et al. Different Somatic Mutations in Multinodular Adrenals With Aldosterone-Producing Adenoma. Hypertension 66, 1014–22 (2015).

33. Gong, S. et al. Primary Aldosteronism: Spatial Multiomics Mapping of Genotype-Dependent Heterogeneity and Tumor Expansion of Aldosterone-Producing Adenomas. Hypertension 80, 1555–1567 (2023).

34. Tamura, A. et al. Somatic KCNJ5 mutation occurring early in adrenal development may cause a novel form of juvenile primary aldosteronism. Molecular and Cellular Endocrinology 441, 134–139 (2017).

35. Maria, A. G. et al. Mosaicism for *KCNJ5* Causing Early-Onset Primary Aldosteronism due to Bilateral Adrenocortical Hyperplasia. American Journal of Hypertension 33, 124–130 (2020).

36. Mölder, F. et al. Sustainable data analysis with Snakemake. F1000Research 10, 33 (2021).

37. Williams, T. et al. International Histopathology Consensus for Unilateral Primary Aldosteronism. The Journal of Clinical Endocrinology and Metabolism 106, 42–54 (2021).

38. Li, H. Aligning sequence reads, clone sequences and assembly contigs with BWA-MEM. (2013) doi:10.48550/arXiv.1303.3997.

39. Cibulskis, K. et al. Sensitive detection of somatic point mutations in impure and heterogeneous cancer samples. Nature Biotechnology 31, 213–9 (2013).

40. Benjamin, D. et al. Calling Somatic SNVs and Indels with Mutect2. (2019) doi:10.1101/861054.

41. Talevich, E., Shain, A., Botton, T. & Bastian, B. CNVkit: Genome-Wide Copy Number Detection and Visualization from Targeted DNA Sequencing. PLoS Computational Biology 12, e1004873 (2016).

42. Dunnen, J. den et al. HGVS Recommendations for the Description of Sequence Variants: 2016 Update. Human Mutation 37, 564–9 (2016).

43. Morales, J. et al. A joint NCBI and EMBL-EBI transcript set for clinical genomics and research. Nature 604, 310–315 (2022).

44. Pedersen, B. et al. Somalier: Rapid relatedness estimation for cancer and germline studies using efficient genome sketches. Genome Medicine 12, 62 (2020).

45. Lerario, A. M. et al. Genetics of aldosterone-producing adenomas with pathogenic KCNJ5 variants. Endocrine-Related Cancer 26, 463–470 (2019).

46. Gao, Y. et al. Evolutionary Characteristics in Primary Aldosteronism Patients. Hypertension 82, 96–105 (2025).

47. Martincorena, I. et al. Universal Patterns of Selection in Cancer and Somatic Tissues. Cell 171, 1029–1041.e21 (2017).

48. Boulkroun, S. et al. Prevalence, Clinical, and Molecular Correlates of *KCNJ5* Mutations in Primary Aldosteronism. Hypertension 59, 592–598 (2012).

49. Åkerström, T. et al. Comprehensive Re-Sequencing of Adrenal Aldosterone Producing Lesions Reveal Three Somatic Mutations near the KCNJ5 Potassium Channel Selectivity Filter. PLoS ONE 7, e41926 (2012).

50. Lenzini, L. et al. A Meta-Analysis of Somatic KCNJ5 K^+^ Channel Mutations In 1636 Patients With an Aldosterone-Producing Adenoma. The Journal of Clinical Endocrinology & Metabolism 100, E1089–E1095 (2015).

51. Nanba, K. et al. Prevalence of Somatic Mutations in Aldosterone-Producing Adenomas in Japanese Patients. The Journal of Clinical Endocrinology & Metabolism 105, e4066–e4073 (2020).

52. Nanba, K. et al. Molecular Heterogeneity in Aldosterone-Producing Adenomas. The Journal of Clinical Endocrinology & Metabolism 101, 999–1007 (2016).

53. Uhlén, M. et al. Tissue-based map of the human proteome. Science 347, 1260419 (2015).

54. Sun, X., Lee, H.-C. & Lu, T. Sorbs2 Deficiency and Vascular BK Channelopathy in Diabetes. Circulation Research 134, 858–871 (2024).

55. Backsch, C. et al. An integrative functional genomic and gene expression approach revealed SORBS2 as a putative tumour suppressor gene involved in cervical carcinogenesis. Carcinogenesis 32, 1100–1106 (2011).

56. Zhao, L. et al. The RNA binding protein SORBS2 suppresses metastatic colonization of ovarian cancer by stabilizing tumor-suppressive immunomodulatory transcripts. Genome Biology 19, 35 (2018).

57. Han, L., Huang, C. & Zhang, S. The RNA-binding protein SORBS2 suppresses hepatocellular carcinoma tumourigenesis and metastasis by stabilizing RORA mRNA. Liver International 39, 2190–2203 (2019).

58. Wang, B., Fan, X., Wang, L. & Wei, X. The RNA-binding protein sorbin and SH3 domain-containing 2 are transcriptionally regulated by specificity protein 1 and function as tumor suppressors in bladder cancer by stabilizing tissue factor pathway inhibitor. Molecular Carcinogenesis 63, 1174–1187 (2024).

