## Supplemental Material for "Somatic variants and possible second-hit mutations in aldosterone-producing adenomas"

[*] Correspondence: frederike.butz@charite.de

[*] Correspondence: bernt.popp@charite.de

- Table S6 | Exome-Wide Filters for the Review of Candidate Second Hits 21

**Supplemental Data 22**

**Supplemental References 22**

### Supplemental Methods

#### Clinical Data

Blood pressure and laboratory values were recorded at diagnosis. Renin was measured as direct renin concentration (DRC) and aldosterone as plasma aldosterone concentration (PAC). Tumor diameter was taken from the pathology report (whole adenoma, including CYP11B2-negative parts).

#### Immunohistochemistry, Tissue Sampling and DNA Isolation

CYP11B2 was detected with the monoclonal antibody clone 41-17B[1] (Sigma-Aldrich, Darmstadt, Germany, MABS1251, dilution 1:750) on an automated Leica

BOND staining platform (Leica Biosystems, Nussloch, Germany). Epitope retrieval used BOND Epitope Retrieval Solution 2 (Leica Biosystems) for 30 minutes, the primary antibody was incubated for 15 minutes, and 3,3’-diaminobenzidine (DAB) from the BOND Polymer Refine Detection Kit (Leica Biosystems) served as chromogen.

The CYP11B2-positive areas of each aldosterone-producing adenoma (APA) were macrodissected. In adenomas with heterogeneous staining, the regions were sequenced separately (Figure S6A): on hematoxylin-eosin and CYP11B2-stained sections, the CYP11B2-positive (functional) and CYP11B2-negative (non-functional) regions of a heterogeneous APA were marked and macrodissected. Some tumors were sequenced from a punch biopsy instead of or in addition to a section: punch biopsies of APA23, APA32 and APA61 were used to optimise exome sequencing; their DNA quality did not differ from DNA extracted from sections, so sections were used for all other samples.

Genomic DNA was isolated from the formalin-fixed, paraffin-embedded (FFPE) tissue with the GeneRead DNA FFPE Kit (Qiagen, 180134), and repeat extractions for control Sanger sequencing with the QIAamp DNA FFPE Advanced Kit (Qiagen, 56604), according to the manufacturers’ instructions. DNA was quantified with Nanodrop and Qubit dsDNA broad-range assays. DNA integrity was measured as the DNA integrity number (DIN; median 2.7, range 1.4–4.9, 92 of 97 sequenced libraries).

#### *KCNJ5* Sanger Sequencing

*KCNJ5* hotspots were amplified with the primers in Table S2 and sequenced by Eurofins Genomics (Ebersberg, Germany) on a 3730xl DNA Analyzer with BigDye Terminator v3 chemistry (Applied Biosystems); the tumor DNA of APA14 to APA73 was sequenced in a single run. Each tumor was sequenced in forward and reverse direction from one PCR product; DNA of 16 tumor samples, including some later excluded, was extracted again and sequenced as a control. One investigator (F.B.) read the traces manually at the two hotspot codons, and automated peak-height ratios at both hotspots served as a cross-check. A second investigator (B.P.) reviewed the 10 traces in which the two readings disagreed, and both investigators made the final call. Low mutant peaks clearly above the local background were scored as mutant. Samples were pseudonymized, and clinical data were not linked to the sequencing results while the traces were read and the exome calls were reviewed. Because only the two hotspot codons were read, the screen cannot exclude other *KCNJ5* variants.

#### Computational Environment

Each analysis step ran in a tagged release of a public Snakemake workflow[2]: sm-alignment (read processing and alignment), sm-calling (somatic and germline variant calling), sm-vcf-annotation (annotation), VariantCentrifuge (filtering and prioritization), sm-cnv-calling (copy-number analysis) and plasmicheck (detection of plasmid DNA). Each workflow ran from a commit verified against its tag, with the version-pinned conda environments it defines. Every run recorded the workflow commit, the executed version and the checksums of the downloaded reference files; Tables S1 and S3 were generated from these records.

#### Read Processing and Alignment

Libraries prepared with the SureSelect XT HS2 DNA Reagent Kit (Agilent, G9984A) carry a molecular barcode (unique molecular identifier, UMI) at the start of both reads. The barcodes were moved from the read sequence into the read tags with fgbio. Adapters were trimmed with BBDuk, without forced trimming of the read starts and without binning of base qualities. Reads were aligned with BWA-MEM[3,4] to the GRCh38 no-alt analysis set[5] and sorted with samtools[6]. Duplicates were marked with GATK MarkDuplicates using the molecular barcodes of both reads. Base qualities were recalibrated with dbSNP[7] and the GATK indel resources as known sites[8]. All steps that operate on target regions used the covered regions of capture design S33266340.

#### Sample Identity Verification

The identity of every library was established from its own sequence before variant calling. Somalier[9] genotyped each of the 97 libraries at common polymorphic sites and computed relatedness and the rate of opposite homozygous genotypes (IBS0) for every pair. Each library was thus compared with the whole cohort, not only with its expected partner. Two libraries were taken to derive from the same individual at a relatedness of at least 0.8 and an IBS0 rate of at most 0.5%. Unlike genotype concordance, IBS0 is not lowered by loss of heterozygosity in tumors.

Genetic sex was inferred from the fraction of reads mapping to chromosome Y. It was compared among all libraries of an individual and, where they disagreed, with the clinical record.

Each library was assigned to the sample its genotype matched, supported by genetic sex and, where informative, known driver variants. The recorded source individual and use of every library were checked against all pairwise Somalier results and the sex calls, and the analysis stopped on any disagreement.

Contamination with DNA from another individual was estimated with GATK GetPileupSummaries and CalculateContamination at common biallelic sites of the GATK gnomAD allele-frequency resource within the targets. Fixed pass, warning and failure limits, set for this cohort, were applied to all libraries (Table S3; Figure S1).

#### Exogenous DNA

Every library was screened for plasmid DNA with plasmicheck. The laboratory in which the DNA was isolated uses expression plasmids carrying wild-type and mutant cDNA of APA genes. Plasmid DNA can mimic a somatic variant, because a mutant cDNA construct yields reads with the mutant allele exactly at the screened hotspot positions. The tool aligns the reads to the human reference and to the laboratory’s plasmid constructs. For each construct, it reports the ratio of reads that align better to the plasmid than to the human locus, and it flags reads spanning a vector–insert junction, which only plasmid DNA produces. One wild-type *KCNJ5* construct was flagged in every library, a systematic false positive, and was excluded from the screen. Reads were not filtered. Calls in flagged libraries were reported with the flag, and normal samples with plasmid DNA were not used (Supplemental Data 1).

#### Panel of Normals

The panel of normals combined the public GATK 1000 Genomes panel with a panel built from the cohort’s own normal samples, which share the FFPE processing and capture chemistry of the tumors. The cohort panel used 20 normal samples, including those of patients whose tumors were excluded. Each had passed all identity checks, had contamination below 1%, carried no curated hotspot variant at an allele fraction of 5% or more with at least 4 variant reads, was not flagged for plasmid DNA and had a plasmid-to-human read ratio below 0.7. Positions within 15 bp of a curated hotspot were masked in the panel, so that a hotspot variant in a normal sample could not suppress the same variant in the tumors.

#### Somatic Variant Calling

Somatic single-nucleotide variants and small insertions and deletions (indels) were called with GATK Mutect2[10,11] over the padded union of the target regions, with the curated hotspots supplied as forced-genotyping alleles. Paired tumors were called against their normal sample (paired mode; 25 analyses). The regions of each heterogeneous adenoma were called jointly against their common normal sample and individually (6 analyses). Tumors without a usable normal sample were called in tumor-only mode (9 analyses). As an independent check of the paired calls, every paired tumor was also called in tumor-only mode, and these calls were prioritized separately.

Read-orientation artifacts, which arise mainly from cytosine deamination in FFPE DNA[12], were modeled with LearnReadOrientationModel. FilterMutectCalls used this model as a prior, together with the contamination estimate and the tumor segmentation from CalculateContamination.

For the copy-number analysis, germline variants were called jointly across all libraries with FreeBayes[13] and normalized with bcftools[6].

#### Hotspot Genotyping and Detection Limits

The curated APA hotspots (72 variants, each on its MANE transcript) were genotyped from the aligned reads with bcftools mpileup, independently of the variant caller. The detection limit of a library is the lowest allele fraction detectable at its least covered hotspot with at least 95% power (at least 4 variant reads, binomial model). It is therefore conservative for all other hotspots. A tumor without a hotspot call is negative only down to this limit. Supplemental Data 1 gives the lowest hotspot depth and the detection limit of each tumor library.

The curated hotspots include the *GNAQ* and *GNA11* Gln209 and the *GNAS* Arg201 codons, which carry co-drivers of *CTNNB1* in APAs[14]. Their positions were checked on the MANE transcripts with Ensembl VEP[15], and the reviewed calls at these codons were inspected in every exome-sequenced tumor.

#### Tumor DNA in Normal Samples

Normal tissue dissected next to an adenoma can contain tumor cells, and Mutect2 then filters true somatic variants as normal artifacts. At curated hotspot positions, variants filtered only as a normal artifact or by the panel of normals were therefore retained if the allele fraction in the normal sample was at most 2% or at most 20% of the tumor allele fraction.

The tumor-in-normal fraction of each pair was estimated from hotspot variants with a tumor allele fraction of at least 5% and at least 4 variant reads. Variant reads in the normal sample counted only if they exceeded the expected sequencing error (one-sided binomial test against a background error of 1%, significance level 1%). A pair without an informative hotspot was reported as unknown, not as free of tumor DNA. A pair whose normal sample contained more tumor than normal DNA was analyzed in tumor-only mode.

#### Annotation and Prioritization

Variants were annotated with SnpEff and SnpSift[16,17] using the GRCh38.p14 database, with MANE Select and Plus Clinical transcripts as the canonical set[18]. Annotation added dbNSFP functional predictions and gnomAD v4.1 allele counts[19,20], ClinVar[21], COSMIC[22] and splice predictions from dbscSNV and SPIDEX. VariantCentrifuge retained a variant if it passed all Mutect2 filters (or met the hotspot exception above), had a high or moderate predicted impact on a MANE transcript of one of the 13 established APA genes, and lay within the read-support, normal allele-fraction and gnomAD limits of Table S3.

#### Copy-Number and Purity Analysis

Copy number was estimated with CNVkit[23] from on-target and off-target read depth against a reference built from the panel-of-normals samples, with circular binary segmentation, allele-frequency information from the germline calls and clonal copy-number calls.

Because these tumors are near-diploid, purity was derived from the allele fraction of the clonal driver, not from the copy-number profile: twice the allele fraction for a heterozygous autosomal driver, and the allele fraction itself for the X-linked *ATP2B3* in male patients. The 21 analyses with such a driver were called with this purity; the other analyses were called without purity adjustment.

An arm-level event was called when at least 70% of the segmented length of a chromosome arm of at least 10 Mb lay below or above the expected copy number; heterochromatin without sequence, such as 9q12, was not counted. The p arms of the acrocentric chromosomes were not assessed (Figure S7).

#### Driver Classification

Expert review of the calls in the established APA genes decided which were somatic drivers. A fixed rule then assigned each driver to one of two tiers. The rule follows the distinction between reported and unreported variants of earlier CYP11B2-guided studies[24–26] and uses the evidence codes of the ClinGen/CGC/VICC oncogenicity standard[27].

- **Confirmed driver:** the same protein change was reported as somatic in an APA, an aldosterone-producing micronodule or nodule by an independent study (OS1), or published functional evidence exists for it (OS2). An in-frame indel also counts as reported when a published indel with a different description encodes the same protein, as happens for deletions within repeated sequence.
- **Probable driver:** the change itself has not been previously reported, but it lies in an established APA gene, at a residue with a reported driver (OM4) or in a functional region with reported drivers (OM1; OM2 for in-frame indels). It must also be absent or extremely rare in gnomAD v4.1 (allele count at most 2; OP4). A missense change must also have a REVEL score of at least 0.644, the calibrated threshold for supporting computational evidence (OP1)[28].

The functional regions (boundaries from UniProt) were:

- *CACNA1D*: the S4 voltage sensors, the S4–S5 linkers and the S6 activation gate[29–31];
- *KCNJ5*: the selectivity filter and the adjacent pore loop[32];
- *ATP2B3*: the Leu424–Val429 deletion hotspot[30,33];
- *MCOLN3*: the S4–S5 region[34].

A tumor of this cohort that had been published before[34] counted as a prior report of its variant, not as independent evidence.

To find prior reports, each driver allele was searched under one- and three-letter names in LitVar2, PubTator3, ClinVar and gnomAD, and in the full texts, tables and supplements of the published APA sequencing studies, including those that study single variants[35–37]. *CACNA1D* alleles were also searched in the numbering of the two older reference transcripts. Each match was checked against its reference codon, and each indel against the mutant protein sequence.

#### Multi-Region (Heterogeneous) Adenomas

Variants were compared between the regions of an adenoma using the per-region calls and the hotspot genotypes. The CYP11B2-negative region was not subtracted from the CYP11B2-positive region, because a driver shared by both regions would otherwise be lost (Figure S6).

#### Structural Mapping

Driver variants were mapped onto the cryo-EM structure of human $Ca_v1.3$ (Protein Data Bank [PDB] entry 7UHG, 3.0 Å)[38] and onto a *KCNJ5* tetramer. The tetramer was assembled by superposing the AlphaFold model AF-P48544-F1 (v6, mean pLDDT 81)[39,40] onto each subunit of the GIRK2 cryo-EM structure (PDB 6XIT, 3.3 Å)[41]. Residues were mapped from MANE Select numbering by pairwise sequence alignment, and the reference amino acid was checked at every position. In-frame indels were marked as residue spans and not modeled. Figure S4 shows positions only and is not evidence of function.

#### Review of Candidate Second Hits

**Filters.** Fixed exome-wide filters narrowed the 55,765 candidate somatic calls to 2,242 calls for review (Table S6; calls per tumor sample and calling mode in Figure S2). A call found in both modes was kept once, in paired mode, so the tumor-only list of a paired tumor holds only the calls not made against its normal sample. Most paired candidates were low-level indels (32,258 of 34,439, median allele fraction 6.5%), of which 385 reached review. The filters keep splice-region variants with a predicted splice effect, COSMIC-listed variants above the gnomAD cut-off, and long indels supported by enough read pairs (thresholds in Table S6).

**Read-level review.** Each call was reviewed in alignment images that showed all reads with their soft-clipped bases, the normal sample of the same patient and the reads after local reassembly by Mutect2. Each call was also re-counted in the aligned reads (after UMI deduplication, counting only reads and bases with mapping and base quality of at least 20). The re-count gave the strand and read-pair orientation bias, the distance to the read end and the variant reads at the same position in every library of the other individuals; for indels, it counted reads with an indel of the same type and size within a few bases. An expert (B.P.) decided all calls classified as somatic or uncertain (383 calls).

**Check against the normal sample.** Every call not classified as an artifact was then re-counted in the normal sample of its patient, including normal samples not used for calling (Supplemental Data 1). A call counted as present there with at least 2 alternate reads in the normal and a normal allele fraction of at least 25% of the tumor allele fraction. It was still kept as somatic if its tumor had a known tumor-in-normal fraction (TiN) of at least 0.05 and the normal-to-tumor allele-fraction ratio was at most 2.5 times the TiN, with a lower allele fraction in the normal than in the tumor. Calls that passed this check are verified; calls in tumors without a usable normal sample are unverified.

**Same-gene scan.** Genes with a somatic call were also searched in all other tumors.

#### Recurrence of Second-Hit Genes

**Null model.** Recurrence was tested against chance under a null model in which the coding mutations of each patient fall into genes in proportion to their MANE Select coding length (length null). The established APA genes were removed, and the number of patients hit per gene followed a Poisson-binomial distribution.

**Recurrence in published APAs.** The primary analysis used independent filtering[42]: the genes with a verified call in our cohort were tested for recurrence in the published APAs (Table S4). Recurrence was tested per gene, with Benjamini–Hochberg correction over these genes, and pooled, as the number of these genes mutated in at least one published APA. The pooled test has no multiple-testing penalty but does not identify individual genes. Sensitivity analyses weighted the genes by the neutral mutation rates of dNdScv[43], doubled the mutation burden of the published lists and added the unverified calls; dNdScv also tested exome-wide selection. Because several studies reported only subsets of their tumors or variants, the doubled burden is the more realistic scenario.

**Recurrence within our cohort.** Under the same null model, the verified calls of each patient were placed into genes in 10,000 simulations, and the number of genes with a call in at least two patients was compared with its simulated distribution (observed and expected counts in the main Results). Because both *SORBS2* variants are of loss-of-function type, the test was repeated after this observation, as an exploratory analysis, for the 46 frameshift, stop-gain, canonical splice-site and splice-region-class calls in 25 patients.

**Wnt pathway (exploratory).** As a pathway-level test, the same null model was applied to a gene set instead of a single gene. The set comprised the 288 genes of the Reactome pathway Signaling by WNT (R-HSA-195721 with its sub-pathways, release 98; *CTNNB1* removed as an established driver)[44]. For each patient, the probability of at least one call in these genes followed from their summed length weights. The number of patients hit was compared with its Poisson-binomial distribution for our verified calls, with the unverified calls added, and for the published studies.

**Power.** Power to detect recurrence within our cohort was calculated under the same null model, for the 31 patients with a paired normal sample and their estimated coding burden. A gene counted as recurrent if its exact p value was below 0.05 divided by the 19,271 genes. For a gene of median coding length (1,293 bp), this required 3 mutated patients. The calculation assumes that every such variant is detected.

#### Clonality of Second Hits

For each verified call, the cancer cell fraction (CCF) relative to the clonal driver of the tumor was estimated as $\text{VAF} \times (p \cdot c + 2(1 - p)) / p$, assuming one mutated copy. Here VAF is the variant allele fraction of the call, $p$ the purity derived from the driver allele fraction and $c$ the copy number of the CNVkit segment that holds the call. For a heterozygous call in a diploid segment, this equals the ratio of the two allele fractions. The 95% confidence interval (CI) was derived from the Wilson interval of the read counts. A call was classified as clonal-like if the upper bound reached 80% and as subclonal otherwise. Heterogeneous adenomas and tumors without a clonal confirmed driver have no purity estimate and were not assessed (Supplemental Data 2).

#### Statistical Analysis

*KCNJ5*-mutant adenomas, defined by the final genotype (Sanger hotspot screen and exome), were compared with all other adenomas. The outcomes were sex, age, tumor diameter, serum potassium, the number and defined daily doses of antihypertensive drugs, plasma aldosterone and aldosterone-to-renin ratio. Differences in proportions are given with 95% CIs by Newcombe’s hybrid score method[45], and differences in continuous variables as Hodges–Lehmann shifts with distribution-free 95% CIs. All p values are two-sided. In the key secondary analysis, the comparison was repeated with *KCNJ5* status defined by the Sanger hotspot screen alone (Table S5).

Missing values were not imputed; each comparison used the patients with data for that variable (Table 1). Estimates are unadjusted, and no subgroup or interaction analyses were done.

### Supplemental Results

#### Sample Identity and Exclusions

For 8 libraries, the genotype-based assignment differed from the laboratory label (original labels in Supplemental Data 1).

The libraries of iAPA5 and iAPA6 fell into two genotype groups, but sex (both patients are men) and drivers could not show which group belonged to which patient. The pathology records resolved this: the iAPA5 samples came from block A of a patient who is also APA45, and the iAPA6 samples from block B, the only block of the other patient. The libraries labeled APA45 matched one of the two genotypes, so that genotype was assigned to iAPA5 and the other to iAPA6. All regions and the normal sample of each patient share one genotype, so the variant calls do not depend on this assignment.

Libraries were excluded from variant calling when the tumor and normal samples of a patient were genetically unrelated (2 libraries), when a sample was contaminated with another patient’s DNA above the failure limit (1 library) or when histological re-evaluation did not confirm an APA (4 libraries). A second sample set from an individual who was already included served only to confirm identity (2 libraries). Normal samples were not used if they derived from another individual (1), contained plasmid DNA (3) or contained tumor DNA (4); their tumors were called in tumor-only mode (Figure S2).

#### *KCNJ5* Sanger Screen

Of the 14 p.(Gly151Arg) variants, 11 were c.451G>A and 3 c.451G>C. In 5 adenomas (APA4, APA62, APA67, APA7, APA16), the mutant peak was low but clearly above the local background. In addition, 1 adenoma had no Sanger result and went directly to exome sequencing.

#### Prior Reports of the Driver Alleles

Of the 24 driver alleles, 19 had been reported before, 1 changed a residue with a reported driver, and 4 lay only in a functional region, 1 of them reported only from this cohort.

#### Tumor Cells in a Normal Sample

In APA72, the normal sample carried the *CACNA1D* driver of the tumor, c.1207G>C p.(Gly403Arg), in 8 of 246 reads (3.1%; tumor 30.2%). This allele fraction is far below that of a heterozygous germline variant and indicates tumor cells in the normal tissue; the variant was called somatic.

#### Comparison of Sanger and Exome Results

In 2 adenomas, the exome showed the *KCNJ5* hotspot variant c.503T>G p.(Leu168Arg) although the Sanger trace was wild type. The two methods had analyzed different DNA, so the results were not comparable:

- **APA58:** the exome found the variant at 27.6% in the tumor and 1.9% in the normal sample; the tube sequenced as tumor by Sanger (section DNA) was genetically the normal (label swap).
- **APA23:** the exome came from a punch biopsy of the CYP11B2-positive area (allele fraction 24.2%, tumor-only mode), the Sanger screen from section DNA, whose trace was clean wild type.

A third Sanger-negative *KCNJ5* variant, c.433G>C p.(Glu145Gln) in APA48 (11.1%), lies within the Sanger amplicon but below its sensitivity (Figure S5).

All tumor traces were re-read against the exome. The 3 in-frame indels found by exome sequencing (APA75 (c.487_488insGTTTCCGAGTCATCACAGAGAAGTGTCCAG p.(Gly153_Pro162dup)); APA87 (c.453_458delGTATGG p.(Tyr152_Gly153del)); iAPA3 (c.470_478delTCACAGAGA p.(Ile157_Glu159del))), first read as wild type, each showed a mixed trace from the indel onward in both reads. No trace showed another indel. c.472A>G p.(Thr158Ala) in APA13 (20.8%), outside the two codons read in the screen, showed a low mutant peak in both reads (Figure S5).

#### Multi-Region (Heterogeneous) Adenomas

In iAPA1 and iAPA3, the driver was found only in the CYP11B2-positive region (c.2239T>C p.(Phe747Leu) in *CACNA1D*, allele fraction 16.8%; c.470_478delTCACAGAGA p.(Ile157_Glu159del) in *KCNJ5*, 16.2%). At the driver position, the CYP11B2-negative region had 0 variant reads of 95 in iAPA1 (CYP11B2-positive region 20 of 116) and 0 of 150 in iAPA3 (17 of 134). In the CYP11B2-negative region, this means an allele fraction below the detection limit at the driver position, 8.0% in iAPA1 and 5.1% in iAPA3 (Supplemental Methods, Hotspot Genotyping and Detection Limits).

Outside the drivers, the review verified 12 somatic calls in the CYP11B2-positive regions and 1 in the CYP11B2-negative regions (*ALOX12*), none in an established APA gene or a Cancer Gene Census gene. None of these calls had a single variant read in the other region of the same adenoma, and no region had an arm-level copy-number event. The CYP11B2-negative regions thus carry no clonal marker that could be traced into the CYP11B2-positive region, so the data do not distinguish independent clones from a CYP11B2-negative precursor.

Tumor purity, FFPE DNA, exome depth and one section per region limit this analysis.

#### Copy Number

Low-level chromosome X losses in APA18, APA19, male patients with copy-number estimates below one, were considered technical. Gains in APA10 (estimated purity 0.16) are uncertain because of low tumor purity.

#### Candidate Second Hits

After read-level and expert review, 119 of the 2,242 reviewed calls were classified as somatic. All 2,242 reviewed calls were then checked in the normal sample of the patient: 44 had variant reads there. In 38, the allele fraction in the normal sample was explained by tumor cells in that sample, and the calls were kept. The other 6 were removed: *DNMT3A* c.1567G>T p.(Glu523*) and *DNAJC13* c.6100C>T p.(Leu2034Phe) in APA44, at the same allele fraction in tumor and normal sample (clonal hematopoiesis or mosaicism), and the rest germline or with a higher allele fraction in the normal sample. One call first classified as uncertain, *ERAP1* c.349delG p.(Glu117fs) in iAPA3-F, was confirmed as somatic on expert review and counted as verified.

Tumors without a usable normal sample had 8 unverified calls: *CDC42EP2* c.377C>G p.(Ala126Gly) (APA51), *DNAAF2* c.964C>G p.(Leu322Val) (APA51), *ERLIN1* c.850G>A p.(Glu284Lys) (APA55), *PSAP* c.259C>A p.(Leu87Ile) (APA51), *BOD1L1* c.566delC p.(Pro189fs) (APA51), *CDH3* c.2317C>G p.(Pro773Ala) (APA51), *DMXL1* c.241T>A p.(Ser81Thr) (APA51), *FRYL* c.8216T>C p.(Ile2739Thr) (APA55). The same-gene scan found one further low-level call near the detection limit, *LCP2* c.1363dupA p.(Thr455fs) in APA23 (5/132 reads, 1/156 in the normal) (Supplemental Data 2).

#### Recurrence of Second-Hit Genes

**Published APAs.** Pooled over the genes with a verified call, p was 0.15 under the length null and 0.054 with dNdScv neutral rates. With the published burden doubled, p was 0.71 and 0.44. Per gene, every q value was 0.79 or higher, and exome-wide dNdScv gave $q = 1$ for every gene (Figure S8).

**Within our cohort.** The exploratory loss-of-function test gave observed 1, expected 0.11 ($p = 0.11$). Counting also the unverified calls gave observed 2, expected 0.66 ($p = 0.14$). Adding the low-level calls of the same-gene scan gave observed 3, expected 0.68 ($p = 0.03$). The additional genes rest on unverified or near-limit calls.

**Wnt pathway (exploratory).** A verified call in a pathway gene (*CLTB*, *TNKS*) was found in 2 patients, against 1.8 expected ($p = 0.55$). Adding the unverified calls gave observed 2, expected 1.9 ($p = 0.57$). In the published studies, 6 patients were hit against 4.6 expected ($p = 0.31$), in *AXIN2*, *FZD4*, *H2BC12*, *MEN1*, *SOX6*, *TRRAP*. The pathway set is broad: besides the WNT ligands and frizzled receptors it contains proteasome, histone and clathrin genes.

**Power.** For a gene of median coding length, the power to detect recurrence was 20% (5%), 61% (10%), 86% (15%), 96% (20%), 99% (25%) and 100% (30%) (in parentheses, the fraction of exome-sequenced adenomas carrying a variant in the gene).

### Supplemental Figures

#### Figure S1 | Sample Quality Control

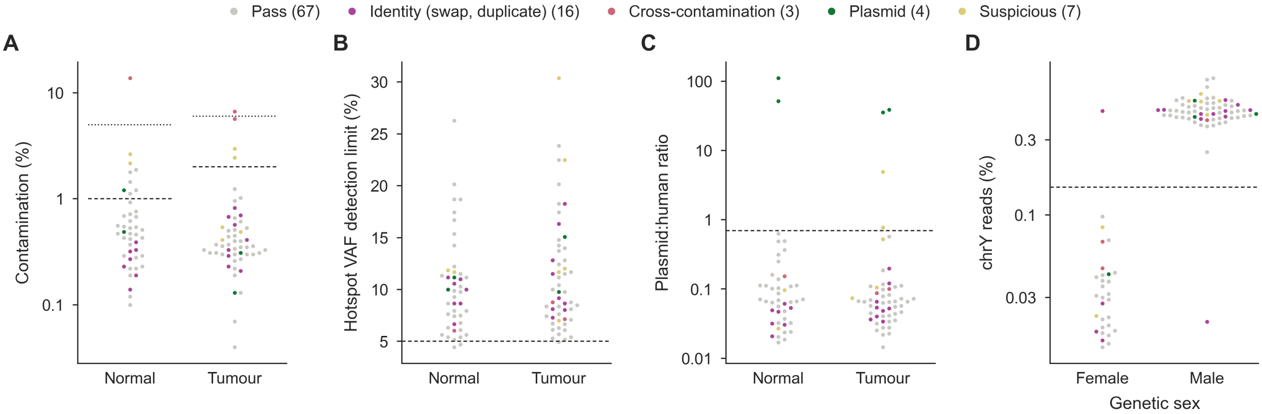

All 97 libraries, colored by verdict (Supplemental Data 1). **A**, Contamination, with the pass and warning limits for normal and tumor samples (Table S3). **B**, Hotspot detection limit as variant allele fraction (VAF), with the calling floor (5%). **C**, Plasmid-to-human read ratio, with the panel-of-normals limit (0.7). **D**, Chromosome Y read fraction by genetic sex, with the male threshold (0.15%).

#### Figure S2 | Paired and Tumor-Only Calling

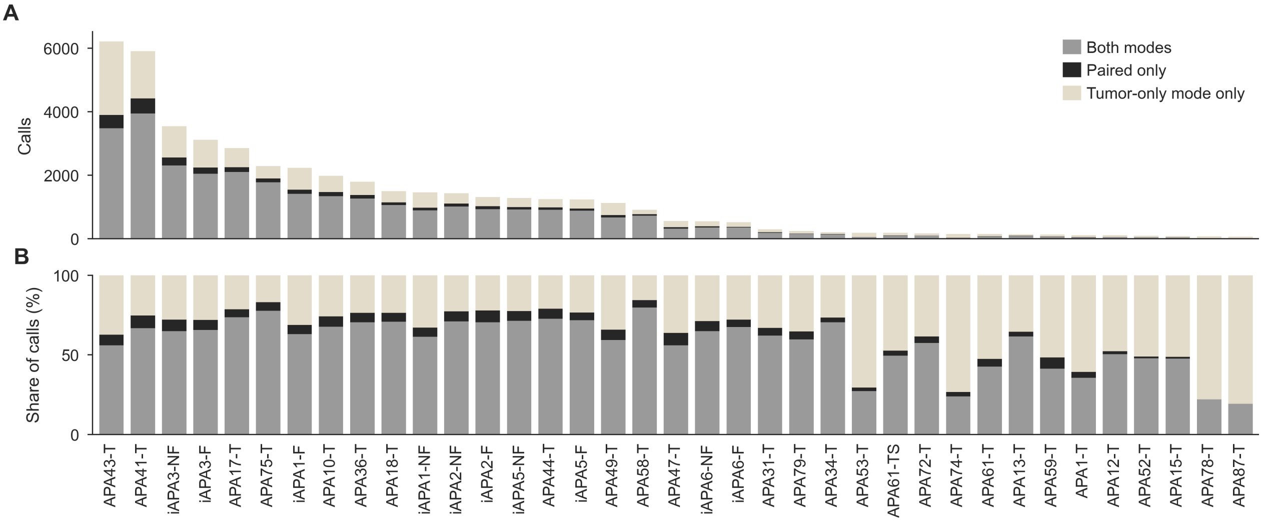

Exome-wide calls per tumor sample in paired and tumor-only mode before review, as counts (**A**) and shares (**B**). Calls made only in tumor-only mode were not filtered against a normal sample and are expected to be mostly germline.

### Figure S3 | Read-Level Evidence for Driver Variants Not Reported Before

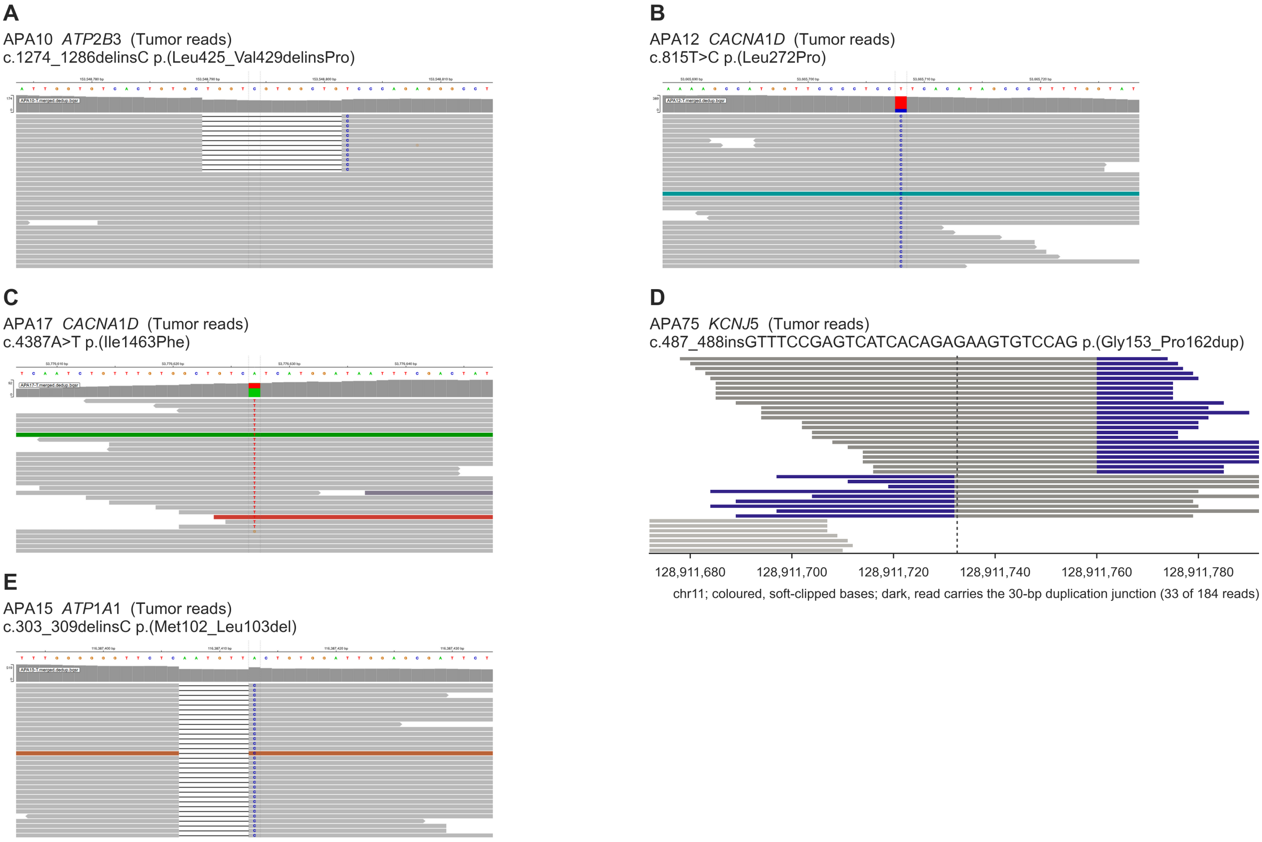

Aligned tumor reads at the driver variants not reported before (**A–D**) and at a second complex indel called as two adjacent records (**E**), from the expert review in the Integrative Genomics Viewer (cropped, otherwise unaltered; reads sorted by the base at the variant position). Black lines, deleted bases; letters, bases that differ from the reference. In **A** and **E**, the deletion and the adjacent substitution lie on the same reads and form one deletion-insertion. **D** shows soft-clipped bases, which accumulate at both ends of the duplicated sequence (dashed line, insertion position).

### Figure S4 | Driver Variants on Channel Structures

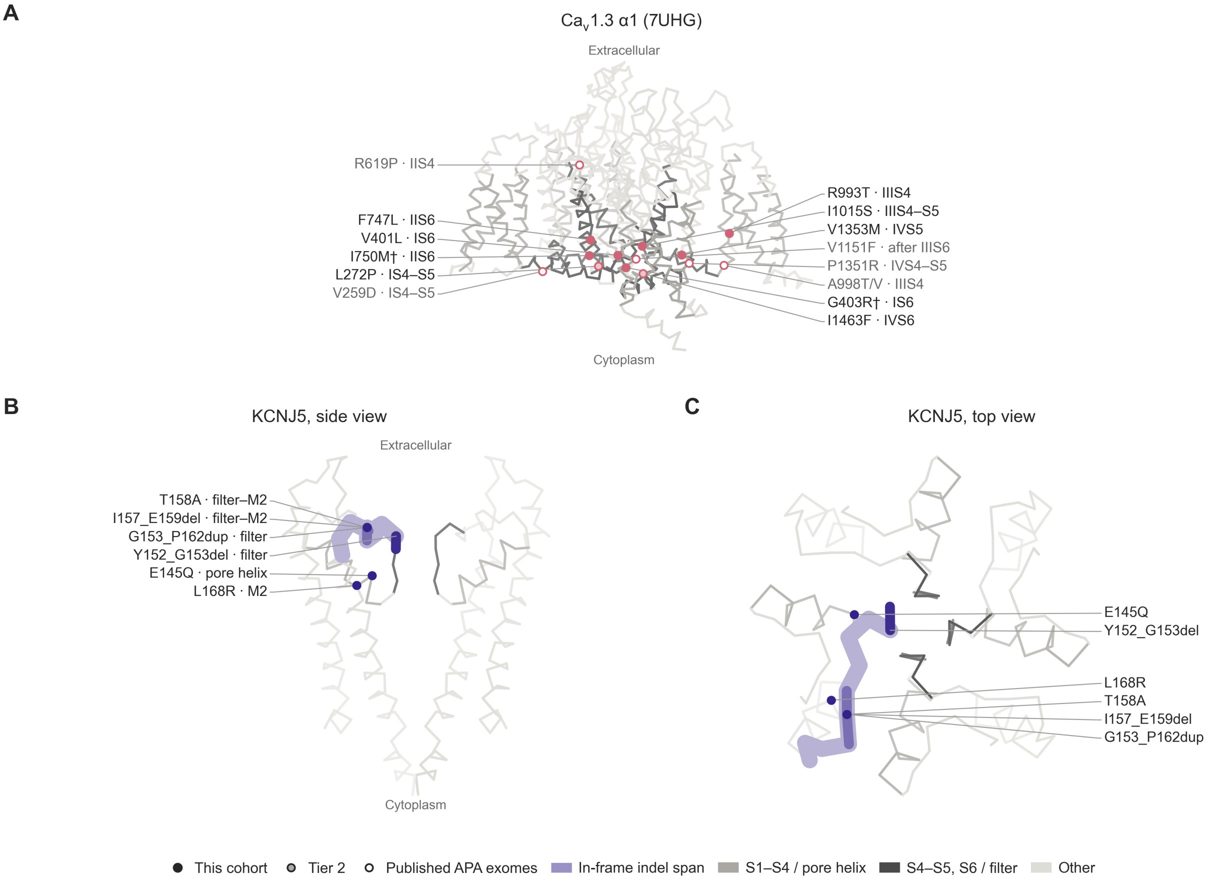

Cα traces (Supplemental Methods). **A**, $Ca_v$1.3 α1 membrane domain (repeats I–IV; PDB 7UHG), side view. **B**, **C**, *KCNJ5* tetramer (AlphaFold AF-P48544-F1 on GIRK2, PDB 6XIT): two opposing subunits, side view (**B**), and the pore from the extracellular side (**C**); variants on one subunit. Filled symbols, this cohort (probable drivers tinted); open, published APA exomes; †, both (as in Figure 3). Mid gray, voltage sensors S1–S4 (**A**) or pore helix (**B**, **C**); dark, S4–S5 linkers and S6 (**A**) or selectivity filter (**B**, **C**); highlighted spans, in-frame indels. One-letter labels with UniProt region; full nomenclature in Table 2.

### Figure S5 | *KCNJ5* Sanger Traces

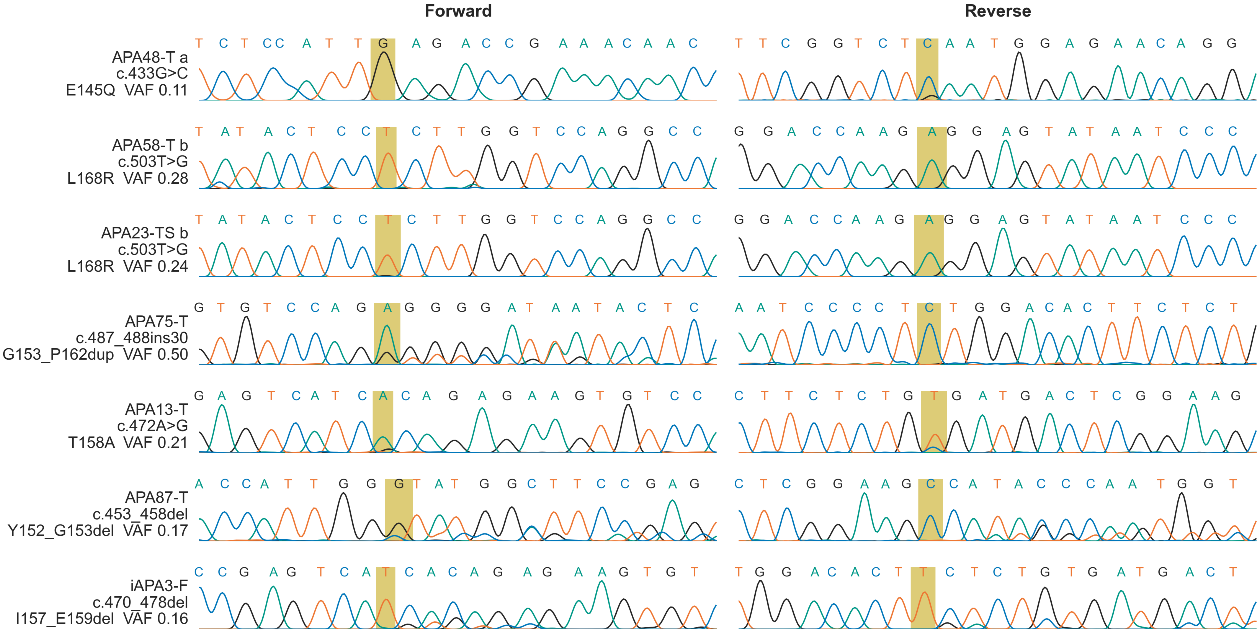

Forward and reverse Sanger traces of the *KCNJ5* variants found by exome sequencing that the hotspot reading missed or first read as wild type. Shading, first variant base; [a], below Sanger sensitivity; [b], Sanger and exome done on different DNA, not comparable (Supplemental Results). Long insertions are labeled by length.

### Figure S6 | CYP11B2 Staining and Driver Reads of Multi-Region Adenomas

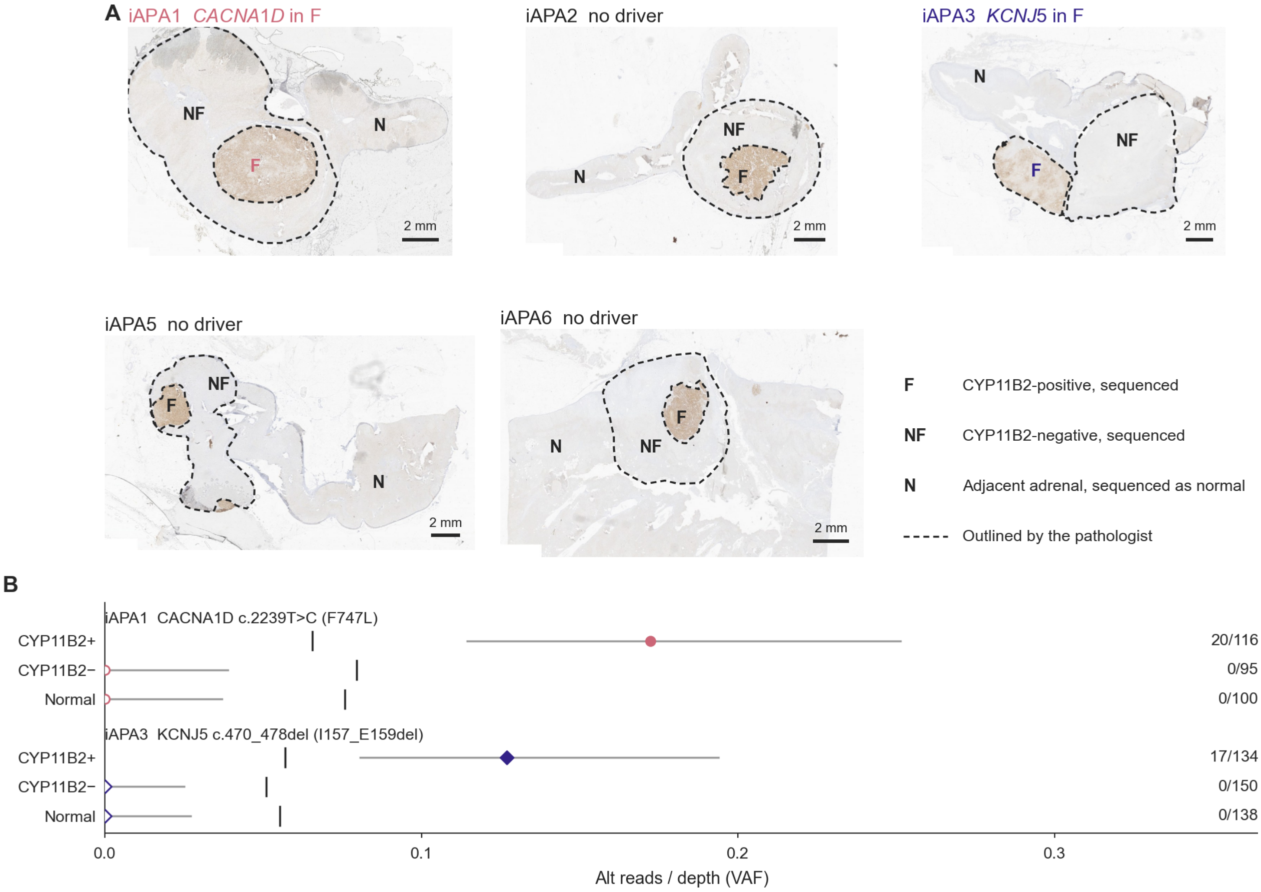

**A**, CYP11B2 immunohistochemistry of the 5 adenomas with heterogeneous staining, with the driver found by exome sequencing. Dashed lines, regions outlined by the pathologist and macrodissected: CYP11B2-positive (F), CYP11B2-negative (NF) and adjacent adrenal sequenced as the normal sample (N). The letter F is colored by the driver found in that region. Scale bars as labeled. **B**, Heterogeneous adenomas with a driver: variant reads over depth (Wilson 95% CI) at the driver position in each region and in the normal sample. Filled symbols, variant reads present; ticks, detection limit at 95% power (Supplemental Methods). Heterogeneous adenomas without a driver are listed in Supplemental Data 1.

#### Figure S7 | Copy-Number Landscape

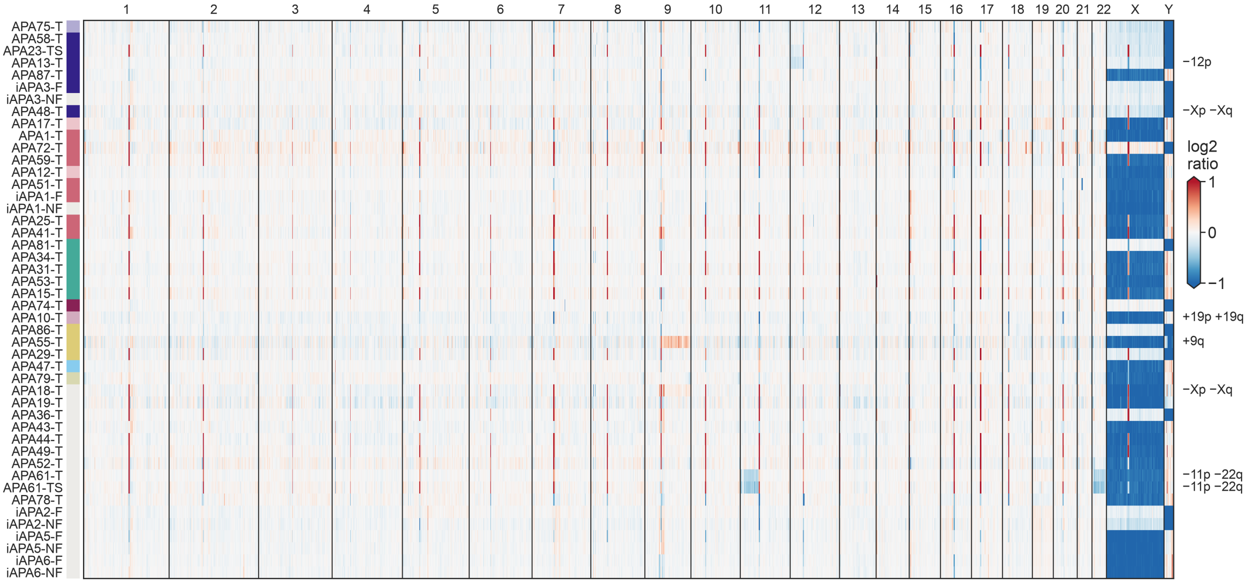

Genome-wide copy number (median log2 ratio, 1-Mb windows) of the exome-sequenced tumor samples and regions, in the row order of Figure 2; left strip, driver gene; right, arm-level events. Lower chromosome X in men and chromosome Y in women reflect sex, not copy-number change. Gains in low-purity samples are uncertain (Supplemental Results).

#### Figure S8 | Second-Hit Recurrence Against Chance

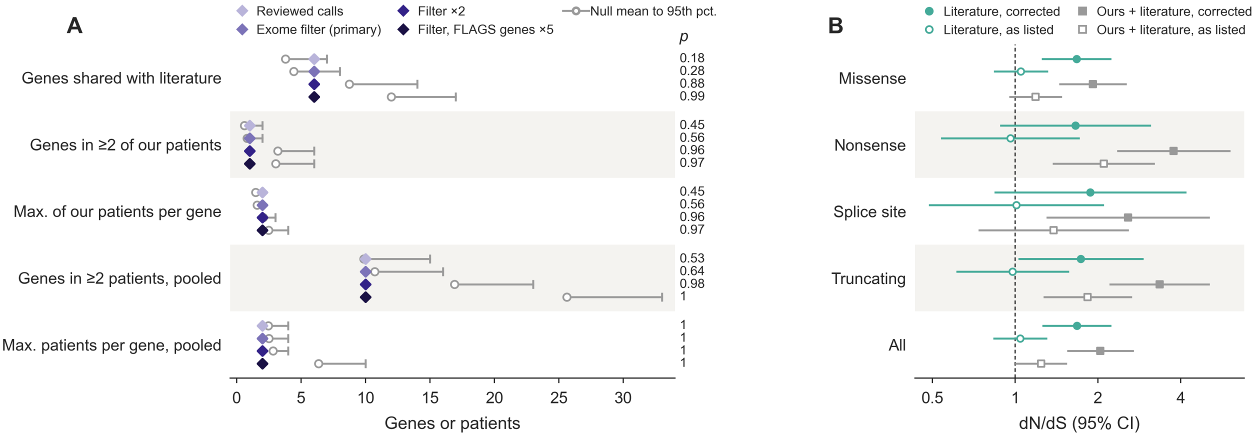

**A**, Tests of whether any gene was mutated more often than expected by chance. Each row is one test statistic, for example the number of genes mutated in at least two of our patients. Diamond, observed value; open circle and bar, value expected by chance (mean to 95th percentile of the simulated null distribution); p, empirical p value. The four diamonds per row assume different numbers of somatic variants per patient (key; Supplemental Methods). An observed value within the bar means no excess over chance. **B**, Ratio of non-synonymous to synonymous variants (dN/dS; dNdScv, 95% CI) by variant class, for the published variant lists alone (green) and combined with our calls (grey); corrected, published burden scaled to the reported variant counts (Table S4). A ratio above 1 (dashed line) indicates selection; the combined runs are inflated because our list contains no synonymous calls.

### Supplemental Tables

#### Table S1 | Software and Resources

| Step | Software or resource | Version | Reference | RRID |
| --- | --- | --- | --- | --- |
| Workflow management | Snakemake | 9.16.3 | [2] | RRID:SCR_003475 |
| Molecular barcode extraction | fgbio | 3.1.2 | | — |
| Adapter trimming | BBDuk (BBTools) | 39.06 | | RRID:SCR_016969 |
| Alignment | BWA-MEM | 0.7.18 | [3,4] | RRID:SCR_010910 |
| Alignment processing | samtools | 1.21 | [6] | RRID:SCR_002105 |
| Duplicates, recalibration, somatic calling | GATK (Mutect2) | 4.6.1.0 | [11,46] | RRID:SCR_001876 |
| Germline calling | FreeBayes | 1.3.10 | [13] | RRID:SCR_010761 |
| Variant processing | bcftools | 1.21 | [6] | RRID:SCR_005227 |
| Annotation | SnpEff, SnpSift | 5.2, 5.2 | [16,17] | RRID:SCR_005191, RRID:SCR_015624 |
| Prioritization | VariantCentrifuge | 0.23.3 | | — |
| Copy number | CNVkit | 0.9.14 | [23] | RRID:SCR_021917 |
| Plasmid detection | plasmicheck | 0.43.0 | | — |
| Identity and relatedness | Somalier | 0.2.19 | [9] | RRID:SCR_028167 |
| Reference genome | GRCh38 no-alt analysis set | | [5] | RRID:SCR_006553 |
| Identity sites | somalier hg38 sites (derived from gnomAD exomes r2.1) | | [9] | |
| Calling resources | GATK hg38 resource bundle: dbSNP 138, Mills and 1000 Genomes gold-standard indels and known indels for recalibration; af-only gnomAD germline resource and 1000 Genomes panel of normals for somatic calling | | [8] | |
| Transcripts | MANE Select and Plus Clinical | 1.4 | [18] | — |
| Functional predictions and gnomAD counts | dbNSFP | 5.2a | [19,20] | RRID:SCR_005178 |
| Clinical variant records | ClinVar | 2026-10-11 | [21] | RRID:SCR_006169 |
| Somatic variant records | COSMIC | v100 | [22] | RRID:SCR_002260 |
| Workflows | sm-alignment, sm-calling, sm-vcf-annotation, sm-cnv-calling | v0.7.0, v1.5.2, v1.5.1, v0.1.4 | | |

Software, reference resources and workflows of the analysis, with their versions. RRID, Research Resource Identifier.

#### Table S2 | Sanger Sequencing Primers

| Gene | Forward primer | Reverse primer |
| --- | --- | --- |
| *KCNJ5* | 5’-CGACCAAGAGTGGATTCCTT-3’ | 5’-AGGGTCTCCGCTCTCTTCTT-3’ |

Primers for the *KCNJ5* hotspot amplicon; positions on NM_000890.5.

#### Table S3 | Analysis Parameters

| Parameter | Value |
| --- | --- |
| Contamination, normal sample: pass / warn | < 1% / ≤ 5% |
| Contamination, tumor sample: pass / warn | < 2% / ≤ 6% |
| Minimum supporting reads (tumor) | 4 |
| Minimum allele fraction (tumor) | 5% |
| Maximum allele fraction (normal) | 2%, or 20% of the tumor allele fraction |
| Maximum gnomAD v4.1 allele count | 2 |
| Hotspot detection: reads / power | 4 / 95% |
| Tumor-in-normal rescue range | 1–20% |
| plasmicheck threshold | 0.8 |
| CNVkit segmentation / call method | cbs / clonal |
| APA genes | *KCNJ5*, *CACNA1D*, *ATP1A1*, *ATP2B3*, *CLCN2*, *CACNA1H*, *SLC30A1*, *CTNNB1*, *GNAQ*, *GNA11*, *CADM1*, *GNAS*, *MCOLN3* |

Thresholds and settings of quality control, variant prioritization, hotspot detection and copy-number calling.

#### Table S4 | Published Exome Studies Used for the Second-Hit Comparison

| Study | Design | Exomes | Patients | Variants | Listed (%) | Factor |
| --- | --- | ---: | ---: | ---: | ---: | ---: |
| Choi[32] | WES with Sanger validation | 4 | 4 | 7 | 76 | 1.31 |
| Scholl[47] | WES | 18 | 2 | 4 | 67 | 1.50 |
| Wu[48] | WES plus targeted sequencing | 40 | 1 | 3 | 100 | 1.00 |
| Beuschlein[33] | exome sequencing of APA and blood | 9 | 7 | 34 | 92 | 1.09 |
| Azizan[29] | exome sequencing of APA and blood or adjacent gland | 13 | 7 | 21 | – | 1.00 |
| Lerario[49] | WES, three callers (lancet, lofreq, mutect) | 14 | 11 | 77 | 79 | 1.27 |
| Gao[50] | WES of microdissected functional nodules and matched hyperplasia | 9 patients (nodule + hyperplasia) | 9 | 189 | – | 1.00 |
| Rege[37] | WES with validation | 2 | 2 | 15 | – | 1.00 |
| Rege[51] | WES with Sanger and amplicon validation | 1 | 1 | 11 | 100 | 1.00 |

| Study | Design | Exomes | Patients | Variants | Listed (%) | Factor |
|---|---|---|---|---|---|---|
| van Rooyen[34] | WES | 2 | 2 | 54 | 90 | 1.11 |

Published studies with a tumor-level variant list, used in the recurrence model (Supplemental Methods). Exomes, exome-sequenced tumors; Patients, patients with a published list; Variants, protein-altering rows, drivers included; Listed, these rows as a percentage of the protein-altering count the authors report (–, not reported); Factor, reported over listed count (at least 1), used to scale the published burden in the corrected analysis.

#### Table S5 | Clinical Differences Between *KCNJ5*-Mutant and Other Adenomas by Genotyping Strategy

| Characteristic | Final genotype: difference (95% CI) | p | Sanger only: difference (95% CI) | p |
|---|---|---|---|---|
| Female sex, percentage points | 48 (25 to 64) | <0.001 | 33 (11 to 52) | 0.0055 |
| Age at adrenalectomy, years | -11 (-16 to -6) | <0.001 | -9 (-14 to -4) | 0.0014 |
| Tumor diameter (pathology), mm | 5 (2 to 7) | 0.0023 | 3 (0 to 6) | 0.02 |
| Serum potassium, mmol/l | -0.1 (-0.4 to 0.2) | 0.34 | -0.1 (-0.4 to 0.1) | 0.29 |
| Antihypertensive drugs, n | 0 (-1 to 0) | 0.13 | 0 (-1 to 0) | 0.37 |
| Antihypertensive DDD | -1.5 (-2.5 to -0.2) | 0.016 | -1.0 (-2.0 to 0.0) | 0.095 |
| Plasma aldosterone, ng/l | -27 (-120 to 81) | 0.55 | 6 (-90 to 120) | 0.86 |
| Aldosterone-to-renin ratio | 14 (-48 to 77) | 0.56 | 32 (-26 to 97) | 0.26 |

Differences are *KCNJ5*-mutant minus other adenomas, in percentage points (Newcombe 95% CI) or as Hodges–Lehmann shifts (95% CI); p, Fisher’s exact or Mann–Whitney U test, two-sided, unadjusted. Final genotype, Sanger screen and exome (42 *KCNJ5*-mutant, 33 other); Sanger only, screen alone (35 and 40), with the 7 exome-only *KCNJ5*-mutant adenomas counted as other. Patients with data per variable as in Table 1. DDD, defined daily doses.

#### Table S6 | Exome-Wide Filters for the Review of Candidate Second Hits

| Step | Rule | Calls | Patients |
|---|---|---|---|
| Candidate calls | Somatic calls with a high or moderate predicted impact on a MANE transcript or in a splice region, all genes | 55,765 | 40 |
| Variant caller | All Mutect2 filters passed | 54,671 | 40 |
| Population frequency | gnomAD v4.1 allele count ≤ 2, or listed in COSMIC | 54,657 | 40 |

| Step | Rule | Calls | Patients |
|---|---|---:|---:|
| Read support | Tumor depth ≥ 20, ≥ 5 variant reads, allele fraction ≥ 5% | 38,126 | 40 |
| Matched normal | Normal allele fraction ≤ 2% or ≤ 0.2 × the tumor allele fraction | 38,125 | 40 |
| Consequence | High or moderate impact, or splice region with a dbscSNV score ≥ 0.6 | 38,125 | 40 |
| Driver review | Not already reviewed as a call in an established APA gene | 38,013 | 40 |
| Artifacts | Removed: insertions and deletions of ≥ 5 bp with < 4 read pairs carrying the alternate haplotype (31,303) or with the haplotype also in the normal (178); genes frequently mutated in exomes, FLAGS[52] (1,580) | 4,952 | 40 |
| Germline guard | Removed: tumor-only calls at an allele fraction of 40–60% or ≥ 90% without a COSMIC entry | 4,020 | 40 |
| Review tiers | A, Cancer Gene Census gene with high impact, COSMIC entry or CADD ≥ 25 (162); B, gene with a call in ≥ 2 patients outside difficult genome regions (758); C, matched-normal call with high impact (302); S, any other second-hit candidate (1,172). Calls in difficult regions (GIAB) were reviewed only as S | 2,394 | 40 |
| Review set | One call per patient and variant, the matched-normal call preferred | 2,242 | 40 |

Tumor-sample calls left after each filter step, down to the set reviewed as candidate second hits; the review set counts each patient and variant once. Patients, patients with at least one call left. Thresholds as in Table S3 where they overlap. GIAB, Genome in a Bottle difficult-region stratifications (low mappability, segmental duplications, tandem repeats).

### Supplemental Data

**Supplemental Data 1** (Excel) | Sample identity and quality control, one row per sequenced library: genetic identity, original laboratory label where it differed, individual, tissue, use in the analysis, panel-of-normals membership, exclusion reason, contamination and, for tumor libraries, the lowest hotspot depth and the detection limit. Column legend on the second sheet.

**Supplemental Data 2** (Excel) | Somatic variants outside the established APA genes: verified calls and unverified calls in tumors without a usable normal sample, with tumor and normal read counts, published APAs with a variant in the gene, per-gene recurrence p, adrenal expression, cancer cell fraction, clonality and interpretation. Column legend on the second sheet.

### Supplemental References

1. Gomez-Sanchez, C. *et al.* Development of monoclonal antibodies against human CYP11B1 and CYP11B2. *Molecular and Cellular Endocrinology* **383**, 111–7 (2014).
2. Mölder, F. *et al.* Sustainable data analysis with Snakemake. *F1000Research* **10**, 33 (2021).

3. Li, H. & Durbin, R. Fast and accurate short read alignment with Burrows-Wheeler transform. *Bioinformatics* **25**, 1754–60 (2009).
4. Li, H. Aligning sequence reads, clone sequences and assembly contigs with BWA-MEM. (2013) doi:10.48550/arXiv.1303.3997.
5. Schneider, V. *et al.* Evaluation of GRCh38 and de novo haploid genome assemblies demonstrates the enduring quality of the reference assembly. *Genome Research* **27**, 849–864 (2017).
6. Danecek, P. *et al.* Twelve years of SAMtools and BCFtools. *GigaScience* **10**, (2021).
7. Sherry, S. *et al.* dbSNP: The NCBI database of genetic variation. *Nucleic Acids Research* **29**, 308–11 (2001).
8. Van der Auwera, G. *et al.* From FastQ data to high confidence variant calls: The Genome Analysis Toolkit best practices pipeline. *Current Protocols in Bioinformatics* **43**, 11.10.1–11.10.33 (2013).
9. Pedersen, B. *et al.* Somalier: Rapid relatedness estimation for cancer and germline studies using efficient genome sketches. *Genome Medicine* **12**, 62 (2020).
10. Cibulskis, K. *et al.* Sensitive detection of somatic point mutations in impure and heterogeneous cancer samples. *Nature Biotechnology* **31**, 213–9 (2013).
11. Benjamin, D. *et al.* Calling Somatic SNVs and Indels with Mutect2. (2019) doi:10.1101/861054.
12. Do, H. & Dobrovic, A. Sequence artifacts in DNA from formalin-fixed tissues: Causes and strategies for minimization. *Clinical Chemistry* **61**, 64–71 (2015).
13. Garrison, E. & Marth, G. Haplotype-based variant detection from short-read sequencing. (2012) doi:10.48550/arXiv.1207.3907.
14. Zhou, J. *et al.* Somatic mutations of GNA11 and GNAQ in CTNNB1-mutant aldosterone-producing adenomas presenting in puberty, pregnancy or menopause. *Nature Genetics* **53**, 1360–1372 (2021).
15. McLaren, W. *et al.* The Ensembl Variant Effect Predictor. *Genome Biology* **17**, 122 (2016).
16. Cingolani, P. *et al.* A program for annotating and predicting the effects of single nucleotide polymorphisms, SnpEff: SNPs in the genome of Drosophila melanogaster strain w1118; iso-2; iso-3. *Fly* **6**, 80–92 (2012).
17. Cingolani, P. *et al.* Using Drosophila melanogaster as a Model for Genotoxic Chemical Mutational Studies with a New Program, SnpSift. *Frontiers in Genetics* **3**, 35 (2012).
18. Morales, J. *et al.* A joint NCBI and EMBL-EBI transcript set for clinical genomics and research. *Nature* **604**, 310–315 (2022).
19. Liu, X., Li, C., Mou, C., Dong, Y. & Tu, Y. dbNSFP v4: A comprehensive database of transcript-specific functional predictions and annotations for human nonsynonymous and splice-site SNVs. *Genome Medicine* **12**, 103 (2020).
20. Chen, S. *et al.* A genomic mutational constraint map using variation in 76,156 human genomes. *Nature* **625**, 92–100 (2024).
21. Landrum, M. *et al.* ClinVar: Improving access to variant interpretations and supporting evidence. *Nucleic Acids Research* **46**, D1062–D1067 (2018).
22. Sondka, Z. *et al.* COSMIC: A curated database of somatic variants and clinical data for cancer. *Nucleic Acids Research* **52**, D1210–D1217 (2024).
23. Talevich, E., Shain, A., Botton, T. & Bastian, B. CNVkit: Genome-Wide Copy Number Detection and Visualization from Targeted DNA Sequencing. *PLoS Computational Biology* **12**, e1004873 (2016).

24. Nanba, K. *et al.* Targeted Molecular Characterization of Aldosterone-Producing Adenomas in White Americans. *The Journal of Clinical Endocrinology and Metabolism* **103**, 3869–3876 (2018).
25. Nanba, K. *et al.* Genetic Characteristics of Aldosterone-Producing Adenomas in Blacks. *Hypertension* **73**, 885–892 (2019).
26. De Sousa, K. *et al.* Genetic, Cellular, and Molecular Heterogeneity in Adrenals With Aldosterone-Producing Adenoma. *Hypertension* **75**, 1034–1044 (2020).
27. Horak, P. *et al.* Standards for the classification of pathogenicity of somatic variants in cancer (oncogenicity): Joint recommendations of Clinical Genome Resource (ClinGen), Cancer Genomics Consortium (CGC), and Variant Interpretation for Cancer Consortium (VICC). *Genetics in Medicine* **24**, 986–998 (2022).
28. Pejaver, V. *et al.* Calibration of computational tools for missense variant pathogenicity classification and ClinGen recommendations for PP3/BP4 criteria. *The American Journal of Human Genetics* **109**, 2163–2177 (2022).
29. Azizan, E. A. B. *et al.* Somatic mutations in ATP1A1 and CACNA1D underlie a common subtype of adrenal hypertension. *Nature Genetics* **45**, 1055–1060 (2013).
30. Fernandes-Rosa, F. L. *et al.* Genetic Spectrum and Clinical Correlates of Somatic Mutations in Aldosterone-Producing Adenoma. *Hypertension* **64**, 354–361 (2014).
31. Omata, K. *et al.* Cellular and Genetic Causes of Idiopathic Hyperaldosteronism. *Hypertension* **72**, 874–880 (2018).
32. Choi, M. *et al.* $K^+$ Channel Mutations in Adrenal Aldosterone-Producing Adenomas and Hereditary Hypertension. *Science* **331**, 768–772 (2011).
33. Beuschlein, F. *et al.* Somatic mutations in ATP1A1 and ATP2B3 lead to aldosterone-producing adenomas and secondary hypertension. *Nature Genetics* **45**, 440–444 (2013).
34. Rooyen, D. van *et al.* Somatic Mutations in *MCOLN3* Are Associated With Aldosterone-Producing Adenomas. *Hypertension* **82**, 1778–1788 (2025).
35. Wang, B. *et al.* Prevalence and Characterization of Somatic Mutations in Chinese Aldosterone-Producing Adenoma Patients. *Medicine* **94**, e708 (2015).
36. Peng, K.-Y. *et al.* Pathophysiological and Pharmacological Characteristics of KCNJ5 157-159delITE Somatic Mutation in Aldosterone-Producing Adenomas. *Biomedicines* **9**, 1026 (2021).
37. Rege, J. *et al.* Somatic SLC30A1 mutations altering zinc transporter ZnT1 cause aldosterone-producing adenomas and primary aldosteronism. *Nature Genetics* **55**, 1623–1631 (2023).
38. Yao, X., Gao, S. & Yan, N. Structural basis for pore blockade of human voltage-gated calcium channel Cav1.3 by motion sickness drug cinnarizine. *Cell Research* **32**, 946–948 (2022).
39. Jumper, J. *et al.* Highly accurate protein structure prediction with AlphaFold. *Nature* **596**, 583–589 (2021).
40. Varadi, M. *et al.* AlphaFold Protein Structure Database in 2024: Providing structure coverage for over 214 million protein sequences. *Nucleic Acids Research* **52**, D368–D375 (2024).
41. Niu, Y., Tao, X., Touhara, K. K. & MacKinnon, R. Cryo-EM analysis of PIP2 regulation in mammalian GIRK channels. *eLife* **9**, e60552 (2020).
42. Bourgon, R., Gentleman, R. & Huber, W. Independent filtering increases detection power for high-throughput experiments. *Proceedings of the National Academy of Sciences* **107**, 9546–9551 (2010).
43. Martincorena, I. *et al.* Universal Patterns of Selection in Cancer and Somatic Tissues. *Cell* **171**, 1029–1041.e21 (2017).

44. Milacic, M. *et al.* The Reactome Pathway Knowledgebase 2024. *Nucleic Acids Research* **52**, D672–D678 (2024).
45. Newcombe, R. G. Interval estimation for the difference between independent proportions: Comparison of eleven methods. *Statistics in Medicine* **17**, 873–890 (1998).
46. McKenna, A. *et al.* The Genome Analysis Toolkit: A MapReduce framework for analyzing next-generation DNA sequencing data. *Genome Research* **20**, 1297–303 (2010).
47. Scholl, U. I. *et al.* Somatic and germline CACNA1D calcium channel mutations in aldosterone-producing adenomas and primary aldosteronism. *Nature Genetics* **45**, 1050–1054 (2013).
48. Wu, X. *et al.* Somatic mutations of CADM1 in aldosterone-producing adenomas and gap junction-dependent regulation of aldosterone production. *Nature Genetics* **55**, 1009–1021 (2023).
49. Lerario, A. M. *et al.* Genetics of aldosterone-producing adenomas with pathogenic KCNJ5 variants. *Endocrine-Related Cancer* **26**, 463–470 (2019).
50. Gao, Y. *et al.* Evolutionary Characteristics in Primary Aldosteronism Patients. *Hypertension* **82**, 96–105 (2025).
51. Rege, J. *et al.* Identification of Somatic Mutations in CLCN2 in Aldosterone-Producing Adenomas. *Journal of the Endocrine Society* **4**, bvaa123 (2020).
52. Shyr, C. *et al.* FLAGS, frequently mutated genes in public exomes. *BMC Medical Genomics* **7**, 64 (2014).
