## Supplementary material for "Somatic variants and possible second-hit mutations in aldosterone-producing adenomas": Major Resources Table

In order to allow validation and replication of experiments, all essential research materials listed in the Methods should be included in the Major Resources Table below. Authors are encouraged to use public repositories for protocols, data, code, and other materials and provide persistent identifiers and/or links to repositories when available. Authors may add or delete rows as needed.

#### Mouse Models

#### Mouse Models Used in This Study

| Strain | Vendor or Source | Background Strain | Sex | Other Information (e.g. breeding scheme for F1, F2…if applicable) | Persistent ID / URL |
| --- | --- | --- | --- | --- | --- |
| Not applicable (no animal experiments) | | | | | |

#### Additional Species Used in This Study (if applicable)

| Strain | Vendor or Source | Background Strain | Sex | Other Information (e.g. breeding scheme for F1, F2…if applicable) | Persistent ID / URL |
| --- | --- | --- | --- | --- | --- |
| Not applicable | | | | | |

#### Antibodies

| Target antigen | Vendor or Source | Catalog # | Working concentration | Lot # (preferred but not required) | Persistent ID / URL |
| --- | --- | --- | --- | --- | --- |
| CYP11B2, clone 41-17B (Gomez-Sanchez et al., 2014) | Sigma-Aldrich, Darmstadt, Germany (Antibody Registry: Millipore) | MABS1251 | 1:750 dilution | — | RRID:AB_2783793 |

#### DNA/cDNA Clones

| Clone Name | Sequence | Source / Repository | Persistent ID / URL |
| --- | --- | --- | --- |
| Not applicable | | | |

#### Cultured Cells

| Name | Vendor or Source | Sex (F, M, or unknown) | Persistent ID / URL |
| --- | --- | --- | --- |
| Not applicable | | | |

#### Data & Code Availability

| Description | Source / Repository | Persistent ID / URL |
| --- | --- | --- |
| sm-alignment v0.7.0: public workflow for read processing and alignment | GitHub (scholl-lab), public; commit 9857a42 | https://github.com/scholl-lab/sm-alignment/tree/v0.7.0 |
| sm-calling v1.5.2: public workflow for somatic and germline variant calling | GitHub (scholl-lab), public; commit 3e4b22e | https://github.com/scholl-lab/sm-calling/tree/v1.5.2 |
| sm-vcf-annotation v1.5.1: public workflow for variant annotation | GitHub (scholl-lab), public; commit 5e206ee | https://github.com/scholl-lab/sm-vcf-annotation/tree/v1.5.1 |

DOI [to be added]

| | | |
| --- | --- | --- |
| VariantCentrifuge v0.23.3: public workflow for variant filtering and prioritization | GitHub (scholl-lab), public; commit 19dca2f | https://github.com/scholl-lab/variantcentrifuge/tree/v0.23.3 |
| sm-cnv-calling v0.1.4: public workflow for copy-number analysis | GitHub (scholl-lab), public; commit cab5018 | https://github.com/scholl-lab/sm-cnv-calling/tree/v0.1.4 |
| plasmicheck v0.43.0: public workflow for detection of plasmid DNA | GitHub (scholl-lab), public; commit de1a75a | https://github.com/scholl-lab/plasmicheck/tree/v0.43.0 |
| Sequencing data | Not deposited in a public repository because they are human genomic data | — |

#### Other

| Description | Source / Repository | Persistent ID / URL |
| --- | --- | --- |
| DNA isolation from FFPE sections | GeneRead DNA FFPE Kit (Qiagen, 180134) | — |
| DNA isolation, repeat extractions for control Sanger sequencing | QIAamp DNA FFPE Advanced Kit (Qiagen, 56604) | — |
| DNA quantification | Nanodrop and Qubit dsDNA broad-range assays | — |
| CYP11B2 immunohistochemistry: staining platform | an automated Leica BOND staining platform (Leica Biosystems, Nussloch, Germany) | — |
| CYP11B2 immunohistochemistry: epitope retrieval | BOND Epitope Retrieval Solution 2 (Leica Biosystems) for 30 minutes | — |
| CYP11B2 immunohistochemistry: detection and chromogen | 3,3'-diaminobenzidine (DAB) from the BOND Polymer Refine Detection Kit (Leica Biosystems) | — |
| KCNJ5 Sanger primers (Table S2) | Forward 5'-CGACCAAGAGTGGATTCCTT-3', reverse 5'-AGGGTCTCCGCTCTCTTCTT-3'; amplicon NM_000890.5 c.366_c.599 (234 bp), entirely within exon 2 | — |
| Sanger sequencing | 3730xl DNA Analyzer with BigDye Terminator v3 chemistry (Applied Biosystems); Eurofins Genomics (Ebersberg, Germany) | — |
| Exome library preparation (molecular | SureSelect XT HS2 DNA | — |

| | | |
| --- | --- | --- |
| barcodes) | Reagent Kit (Agilent, G9984A) | |
| Exome capture | SureSelect XT HS Human All Exon V8 (Agilent), design S33266340 | — |
| Exome sequencing | NovaSeq X Plus (Illumina), paired-end reads of 101 bp; BIH/MDC Genomics Technology Platform | — |
| Variant annotation database | SnpEff GRCh38.p14 | — |
| Workflow management: Snakemake 9.16.3 | Mölder et al., 2021 | RRID:SCR_003475; https://doi.org/10.12688/f1000research.29032.3 |
| Molecular barcode extraction: fgbio 3.1.2 | — | — |
| Adapter trimming: BBDuk (BBTools) 39.06 | — | RRID:SCR_016969 |
| Alignment: BWA-MEM 0.7.18 | Li et al., 2009; Li et al., 2013 | RRID:SCR_010910; https://doi.org/10.1093/bioinformatics/btp324; https://doi.org/10.48550/arXiv.1303.3997 |
| Alignment processing: samtools 1.21 | Danecek et al., 2021 | RRID:SCR_002105; https://doi.org/10.1093/gigascience/giab008 |
| Duplicates, recalibration, somatic calling: GATK (Mutect2) 4.6.1.0 | McKenna et al., 2010; Benjamin et al., 2019 | RRID:SCR_001876; https://doi.org/10.1101/gr.107524.110; https://doi.org/10.1101/861054 |
| Germline calling: FreeBayes 1.3.10 | Garrison et al., 2012 | RRID:SCR_010761; https://doi.org/10.48550/arXiv.1207.3907 |
| Variant processing: bcftools 1.21 | Danecek et al., 2021 | RRID:SCR_005227; https://doi.org/10.1093/gigascience/giab008 |
| Annotation: SnpEff, SnpSift 5.2, 5.2 | Cingolani et al., 2012; Cingolani et al., 2012 | RRID:SCR_005191, RRID:SCR_015624; https://doi.org/10.4161/fly.19695; https://doi.org/10.3389/fgene.2012.00035 |
| Prioritization: VariantCentrifuge 0.23.3 | — | — |
| Copy number: CNVkit 0.9.14 | Talevich et al., 2016 | RRID:SCR_021917; https://doi.org/10.1371/journal.pcbi.1004873 |
| Plasmid detection: plasmicheck 0.43.0 | — | — |
| Identity and relatedness: Somalier 0.2.19 | Pedersen et al., 2020 | RRID:SCR_028167; https://doi.org/10.1186/s13073-020-00761-2 |
| Reference genome: GRCh38 no-alt analysis set | Schneider et al., 2017 | RRID:SCR_006553; https://doi.org/10.1101/gr.213611.116 |
| Identity sites: somalier hg38 sites (derived from gnomAD exomes r2.1) | Pedersen et al., 2020 | https://doi.org/10.1186/s13073-020-00761-2 |
| Calling resources: GATK hg38 resource bundle: dbSNP 138, Mills and 1000 Genomes gold-standard indels and known indels for recalibration; af-only gnomAD germline resource and 1000 Genomes panel of normals for somatic calling | Van der Auwera et al., 2013 | https://doi.org/10.1002/0471250953.bi1110s43 |
| Transcripts: MANE Select and Plus Clinical 1.4 | Morales et al., 2022 | https://doi.org/10.1038/s41586-022-04558-8 |

DOI [to be added]

| | | |
| --- | --- | --- |
| Functional predictions and gnomAD counts: dbNSFP 5.2a | Liu et al., 2020; Chen et al., 2024 | RRID:SCR_005178; https://doi.org/10.1186/s13073-020-00803-9; https://doi.org/10.1038/s41586-023-06045-0 |
| Clinical variant records: ClinVar 2026-10-11 | Landrum et al., 2018 | RRID:SCR_006169; https://doi.org/10.1093/nar/gkx1153 |
| Somatic variant records: COSMIC v100 | Sondka et al., 2024 | RRID:SCR_002260; https://doi.org/10.1093/nar/gkad986 |
| Cav1.3 cryo-EM structure: PDB 7UHG, 3.0 Å | Yao et al., 2022 | RRID:SCR_012820; https://files.rcsb.org/download/7UHG.cif.gz; https://doi.org/10.1038/s41422-022-00663-5 |
| GIRK2 cryo-EM structure: PDB 6XIT, 3.3 Å | Niu et al., 2020 | RRID:SCR_012820; https://files.rcsb.org/download/6XIT.cif.gz; https://doi.org/10.7554/elife.60552 |
| KCNJ5 AlphaFold model: AF-P48544-F1 v6 | Jumper et al., 2021; Varadi et al., 2024 | RRID:SCR_023662; https://alphafold.ebi.ac.uk/files/AF-P48544-F1-model_v6.cif; https://doi.org/10.1038/s41586-021-03819-2; https://doi.org/10.1093/nar/gkad1011 |

DOI [to be added]

### ARRIVE GUIDELINES

The ARRIVE guidelines (https://arriveguidelines.org/) are a checklist of recommendations to improve the reporting of research involving animals. Key elements of the study design should be included below to better enable readers to scrutinize the research adequately, evaluate its methodological rigor, and reproduce the methods or findings.

Not applicable (no animal experiments).

DOI [to be added]
